# Generative AI Use Across Profiles of Mental Disorders, Help-seeking and Treatment: Latent Class Analysis

**DOI:** 10.64898/2026.12.17.26370781

**Authors:** Lotenna Olisaeloka, Richard J Munthali, Daniel V Vigo

## Abstract

**Background:** General-purpose generative AI (GenAI) chatbots have emerged as a source of mental health and emotional support, but how this use relates to psychiatric burden, treatment, and unmet care needs remains unclear.

**Objective:** To examine GenAI use for support across distinct profiles of psychiatric burden (common and severe mental disorders, functional impairment, suicidality), perceived need, and treatment status among Canadian university students.

**Methods:** We analyzed one year (May 2025–April 2026) of repeated cross-sectional data (n=1,067) from the World Health Organization World Mental Health International College Student survey in Canada. Latent class analysis identified profiles from nine indicators of psychiatric burden, help-seeking, treatment, and psychosocial context. Sociodemographic correlates of class membership and past-year GenAI use for mental health support were estimated using the bias-adjusted maximum likelihood three-step method, with the Bolck-Croon-Hagenaars (BCH) method and survey-weighted models as sensitivity analyses. Purposes, frequency, and perceived impact of GenAI use were compared across classes.

**Results:** Four distinct latent classes were identified: Low burden/no care (31.9%), Mild burden/received care (25.3%), Moderate burden/no care (16.2%) and High burden/received care (26.7%). Women and sexual minority students were more likely, and Asian students less likely, to belong to care-engaged classes. One in four students (25.2%, 95% CI 22.7%–27.9%) had used GenAI for mental health support in the past year. Adjusted annual use prevalence differed significantly across classes (P < .001). GenAI use was more than three times higher in the High burden class (41.6%, 95% CI 35.1%–48.3%) compared to the Low burden class (11.5%, 95% CI 7.5%–15.7%), with the Mild (28.8%) and Moderate (20.8%) burden classes in between. Findings were consistent across sensitivity analyses. Overall, most GenAI users (59.6%) had received no treatment in the past year, including 84% of users in the Moderate burden class who had neither received care nor sought help online. Use as an alternative or supplement to therapy ranged from 18.1% in the Low burden class to 53% in the High burden class (P = .002). Nearly three-quarters of users in each class, even those in the High burden class, perceived a positive impact.

**Conclusions:** GenAI use for mental health support is jointly linked to psychiatric burden, help-seeking and treatment patterns. Use was highest among those with the most severe mental problems who were already engaged with care. Students with considerable burden who had not received professional care also turned to GenAI. Ensuring that GenAI tools adequately recognize risk and connect students to appropriate services should be a priority for developers, institutions and regulators.

## Introduction

Mental disorders are common among young people, yet most go untreated. In the WHO World Mental Health International College Student (WMH-ICS) surveys, one in three students screened positive for a mental disorder [1]. Despite this substantial burden, only about a quarter to a third of students with mental disorders receive treatment [2,3]. Both structural and attitudinal barriers contribute to the treatment gap, including affordability, time constraints, stigma, low perceived need and a preference for self-management [2,4]. Access to mental healthcare is also uneven across sociodemographic groups, varying by gender, race/ethnicity, and sexual orientation [5,6].

General-purpose generative AI (GenAI) chatbots, such as ChatGPT, Gemini and Claude, have quickly become a new source of support. They are free or low cost, available at any time, and allow users to seek help privately. Emerging findings across different settings show that young people increasingly use GenAI for mental health support, particularly those with greater distress. In a US national survey, 19.2% of adolescents and young adults reported using GenAI for mental health advice in 2025, an increase of about 50% from the previous year [7,8]. At a UK university, a study found that one in four students had used GenAI for mental health support in the past six months [9]. Another English study found only 2.7% past-year GenAI use prevalence among school students aged 11-18 [10]. Meanwhile, among school students in Ontario, Canada, about one in five (21.1%) had turned to an AI chatbot for emotional support [11]. In our earlier population-based study, one in four (25.2%) Canadian students had use GenAI for mental health support in the past year, with 30.6% reporting lifetime use [12,13]. Use differed by ethnicity and sexual orientation and was more common among students with greater psychiatric morbidity, prior digital help-seeking, and lower social support [12,13].

The use of GenAI chatbots for mental health or emotional support has raised significant concerns because these tools were neither designed nor evaluated for such purposes. AI chatbots respond inconsistently to suicide risk, and their tendency to agree with users can reinforce distorted or delusional beliefs [14,15]. It is therefore important to understand who relies on them, and alongside what other support. Previous studies have examined one characteristic at a time, such as demographics, symptom severity, or trust in AI [7–9,11,12,16]. However, they do not show how GenAI use relates to a user’s position on the help-seeking pathway. Specifically, whether they have clinical need, whether they recognize it, and whether they are already in treatment or seek support through other means. Prior research on GenAI use for mental health has primarily relied on variable-centered regression models, which estimate the average association of each factor while assuming these relationships operate uniformly across the population [17]. Latent class analysis (LCA) takes a different, person-centered approach, identifying unobserved subgroups of individuals who share similar patterns across multiple characteristics [18,19]. LCA has been used to describe distinct symptoms and help-seeking profiles among people with mental health and substance use problems [20,21]. We therefore employed LCA in this study to examine whether GenAI use for mental health support differs across profiles of psychiatric burden, help-seeking, and treatment among Canadian university students. Specifically, we aimed to:

1. identify latent classes of students based on psychiatric burden, perceived need, treatment status, and psychosocial context;
2. characterize the sociodemographic composition of each latent class;
3. estimate the association between class membership and GenAI use for mental health support; and
4. examine whether the frequency, purpose, and perceived impact of use differ across latent classes.

## Methods

### Study Design and Data Source

This study utilized data from the Canadian arm of the World Health Organization (WHO) World Mental Health International College Student (WMH-ICS) survey [22]. The WMH-ICS initiative generates global epidemiological data on the prevalence, correlates and treatment of mental disorders among post-secondary students. The survey includes diagnostic screening modules and severity indicators for mental and substance use disorders based on the WHO Composite International Diagnostic Interview (CIDI). It also includes information on sociodemographic characteristics, risks and other contextual factors, help-seeking behaviours, treatment access and barriers to care [23].

The WMH-ICS survey has been administered continuously in Canada since February 2020. Currently, biweekly stratified random samples of 350 enrolled students are invited, with stratification by sex, age group, year of study and international-student status. Recruitment follows a multi-contact protocol described in the published protocol [22]. Questionnaire items on the use of general-purpose generative AI (GenAI) chatbots for mental health and emotional support were added in April 2025 following an ethics amendment (**Multimedia Appendix 1**) [13]. These data overlap with those of our earlier report on the prevalence and correlates of GenAI use; the present study addresses a different question, using a person-centred approach.

The present analysis used 12 months of repeated cross-sectional data collected between May 2025 and April 2026. This period included 25 survey waves, yielding 1,883 responses. The adjusted response rate (ARR) was 21.5%, calculated based on the American Association for Public Opinion Research weighted Response Rate 1 (AAPOR RR1w) for two-phase survey designs used in the WMH-ICS [24]. Final post-stratification weights were constructed by the WMH-ICS Canada team to account for non-differential response and to align the sample with university enrolment totals by gender, age, year of study, and international-student status. More details of the survey methodology including its multi-contact recruitment process are described in the published survey protocol and a companion study using the same dataset [12,22]. The final analytical sample comprised 1,067 respondents who reached and provided a valid response to the GenAI use item. The study reporting was guided by the STROBE guidelines for cross-sectional studies and the Checklist for Reporting Results of Internet E-Surveys (CHERRIES) [25,26].

### Ethics

All procedures were conducted in accordance with the ethical standards outlined in the Tri-Council Policy Statement: Ethical Conduct for Research Involving Humans (TCPS 2) and with the Declaration of Helsinki (1975, as revised in 2013) [27,28]. The study was approved by the Behavioural Research Ethics Board of the University of British Columbia (H19-02538). Participation was voluntary, and all students provided informed consent before completing the survey. On completion, students received a tailored list of support services based on their responses [22].

### Latent Class Indicators

Selection of indicators was informed by Andersen’s Behavioural Model of Health Service Use, which conceptualizes healthcare utilization as influenced by predisposing characteristics, enabling resources, and perceived or evaluated health needs [29]. Drawing on this framework, nine indicators were selected to capture clinical burden, perceived need, treatment status, and psychosocial context. Predisposing characteristics were examined separately as covariates of class membership.

#### Psychiatric burden and severity

Five indicators captured diagnosis and severity, based on the WHO Composite International Diagnostic Interview (CIDI) DSM-5 based screening criteria. Common mental disorder (CMD) was operationalized as the number of past-year conditions (0, 1, or ≥2), including major depressive disorder (MDD), generalized anxiety disorder (GAD), social anxiety disorder (SAD), post-traumatic stress disorder (PTSD), and eating disorders. Severe mental illness (SMI) was defined as past-year bipolar disorder or a positive psychosis screener. Alcohol or substance use disorder was defined as a positive screen for either condition in the preceding 12 months. Suicidality indicated past-year suicidal ideation or attempt. Functional impairment was defined as severe or very severe interference with academic performance, personal or social life attributable to mental health or substance use problems within the past year. Role impairment of this kind is used to assess the severity in the World Mental Health survey [30].

#### Perceived need and treatment status

Two indicators captured perceived need, treatment/care status, and digital help-seeking. Treatment was defined as having received psychological counselling or medication in the preceding 12 months. Accounting for the survey routing, perceived need and treatment status were constructed as a three-category nominal variable distinguishing (1) no perceived need and no treatment (No Need) (2) perceived need without treatment (Unmet Need) and (3) treatment received within the past year (Treatment Received). Because perceived need was assessed only among respondents who had not received care, the composite indicator accommodated the questionnaire’s skip logic without treating unobserved perceived need among treated respondents as reported need. Retaining treatment and perceived need as separate indicators would have introduced a structural dependency between them, which could violate the local independence assumption of LCA [31,32]. Digital help-seeking was defined as having previously sought information, help or treatment for an emotional or substance use problem on the internet or through digital tools.

#### Social context

Social context was captured by social support and psychosocial stress. Social support reflected the extent to which students could rely on others for emotional support and was categorized as high (a lot), moderate (somewhat) or low (a little or not at all). Psychosocial stress was defined as severe or very severe stress in any relevant domain, including academic, financial, health, family, and interpersonal concerns.

### Study Outcomes

The primary outcome was past-year use of a GenAI chatbot for mental health or emotional support. Respondents reporting occasional, monthly, weekly, or daily use were classified as users; those reporting no lifetime use or use occurring only more than 12 months previously were classified as non-users. Lifetime GenAI use (ever-use) was examined as a secondary outcome. Among GenAI users, additional outcomes included purposes of use, frequency, and perceived impact. Purpose of use was assessed among past-year users with a multiple-response item and grouped into four constructs: informational (information or advice about mental health or substance use), emotional support (emotional support, companionship or reducing loneliness), coping (managing stress and general well-being) and therapy (use as an alternative or supplement to therapy or counselling). Frequency of use among past-year users was dichotomized as regular (monthly or more often) or occasional (less than monthly). Perceived positive impact indicated a somewhat or very positive effect on respondents’ mental health or emotional needs.

### Covariates and Descriptive Characteristics

Covariates comprised predisposing factors based on Andersen’s behavioural model that precede need and care profile, including age, gender, race/ethnicity, sexual orientation, and immigrant status. Age was categorized as 16–20, 21–24, 25–29, or ≥30 years. Sexual orientation was coded as heterosexual or sexual minority (lesbian, gay, bisexual, another non-heterosexual identity, or not sure). Race/ethnicity was grouped as White, Asian, or other racial/ethnic groups (comprising Black, Hispanic, Indigenous, multi-racial) for regression analyses because of sparse categories. Additional characteristics, including adverse life events, self-rated mental health, and perceived barriers to care, were used to describe the identified classes but were not included as class-defining indicators. Barriers to care were assessed only among students who reported perceived need without receiving care and therefore could not serve as indicators for the full sample. Barriers were grouped as structural (cost, not knowing where to go, time or transport), stigma-related (embarrassment, concern about being treated differently) and self-management (wanting to handle the problem alone). Adverse life experience was an endorsement of any past-12-month adverse/traumatic events including bullying, physical assault, emotional abuse, sexual harassment, and sexual assault or rape. Self-rated mental health was coded as good or better, fair, or poor, and was not used as an indicator because of variable overlap with clinical burden and perceived need.

### Statistical Analysis

Sample characteristics were summarized overall and by past-year GenAI use. Categorical variables were presented as frequencies and percentages. Differences between users and non-users were assessed with Pearson’s chi-square test, or Fisher’s exact test with Monte Carlo P value (10,000 replicates) when any expected cell count was below five.

#### Latent Class Analysis and Model Selection

We conducted the latent class analysis (LCA) using the poLCA package in R [33]. Latent class models with one to six classes were estimated on the nine indicators by maximum likelihood using the expectation-maximization algorithm. Each model was estimated using 200 random starting values, with a maximum of 5,000 iterations, to reduce the risk of convergence to local likelihood maxima [33]. Respondents with partially missing indicator data were retained, with estimation based on their observed indicator responses. Class enumeration was based solely on the measurement model, without covariates or outcomes, so that class formation was not influenced by the variables later related to the classes [18].

The number of classes was selected by considering goodness of fit, classification quality, class size and substantive interpretability [18]. Relative fit was assessed using the maximized log likelihood (LL), Bayesian information criterion (BIC) and the sample-size-adjusted BIC (aBIC). Higher log likelihood and lower information criterion values indicated better fit. The Akaike information criterion was not used because it tends to overestimate the number of classes in latent class models, whereas the BIC performs better [34]. The Bootstrap Likelihood Ratio Test (BLRT) compared successive models with *k* − 1 and *k* classes using 500 valid parametric bootstrap replications per comparison [34]. Entropy and average posterior probabilities were examined as indicators of classification certainty rather than primary model-selection criteria. Values of 0.70 or higher were taken as a guide to adequate separation [18,35]. Where these criteria did not agree on a single solution, the adjacent solution was also examined as an exploratory analysis.

The stability of the selected solution was further assessed using 500 additional random starting values, and replication of the best log likelihood was examined. Local independence was evaluated using bivariate residuals for all 36 indicator pairs, with values above 3.84 considered indicative of possible dependence [36]. Classes were interpreted from their item-response probabilities and labelled according to their dominant patterns of clinical burden, perceived need, and care status. For descriptive purposes, students were assigned to their most likely class (modal assignment), and classes were compared on sociodemographic characteristics and relevant descriptive variables.

#### Covariates of Class Membership

Covariates and outcomes were related to the latent classes using the bias-adjusted maximum-likelihood (ML) three-step approach [37]. The measurement model was estimated first (unconditional LCA), individuals were subsequently assigned to classes (classification and error calculation), and class assignments were finally related to external variables while accounting for classification error (auxiliary variable modelling with bias adjustment). This avoids the shifts in class definition that can occur when external variables are entered directly into the latent class model, and the attenuation of associations that results from treating modal class assignment as error-free [37,38]. Posterior membership probabilities from the selected model were used to derive a classification-error matrix representing the probability of assignment to each modal class conditional on true latent class membership. Multinomial logistic regression models were estimated incorporating this fixed matrix to correct for imperfect classification [37].

Associations between the covariates and class membership were expressed as relative risk ratios (RRRs). The primary class membership regression included respondents with complete covariate data. Due to sparse representation, gender-diverse respondents were excluded from this regression, and a sensitivity analysis replaced gender with sex assigned at birth. Confidence intervals were estimated using 1,000 nonparametric bootstrap resamples with the classification-error matrix held fixed.

#### Association Between Latent Class Membership and GenAI Use

To examine how past year GenAI use varied across latent classes, the primary analysis employed a classification-error adjusted maximum likelihood (ML) distal outcome model [37]. This approach estimates the probability of GenAI use within each class while accounting for uncertainty in modal class assignment. Adjusted models included factors that precede class membership indicators or may independently influence GenAI use: age, gender, race/ethnicity, sexual orientation, and immigrant status. These models allowed baseline probabilities of GenAI use to vary across classes (class-specific intercepts) while assuming demographic factors exerted the same effect across all classes (common slopes). Gender was represented using three categories, allowing gender-diverse respondents to be included. Adjusted class-specific probabilities were obtained through marginal standardization, averaging predicted probabilities across the covariate distribution of the analytical sample [39].

Unadjusted and adjusted prevalence estimates were reported with 95% confidence intervals derived from 1,000 bootstrap resamples. Overall differences across the four classes were tested with an omnibus Wald test, followed by all six pairwise contrasts, expressed as differences in percentage points with Holm adjustment for multiple comparisons [40]. Because the adjusted model was restricted to students with complete covariates, the unadjusted model was also refitted in this subsample to distinguish the effect of adjustment from that of the change in sample.

Exploratory analyses evaluated differences across latent classes in purposes, frequency, and perceived impact using the same approach and classification-error matrix. Inferential tests were conducted only if every class included at least 30 users. Each outcome was tested with an omnibus Wald test, and the four purpose tests were treated as one family with Benjamini–Hochberg adjustment [41]. Pairwise contrasts with Holm adjustment were examined where the omnibus test was significant. Confidence intervals for all three-step estimates were derived from 1,000 nonparametric bootstrap replicates using the percentile method, and Wald tests used the bootstrap covariance matrix. Because the measurement model was treated as fixed, these intervals do not include uncertainty from estimating the latent class model and may therefore be slightly narrow [38].

#### Sensitivity Analyses

Several sensitivity analyses assessed the robustness of the main findings. First, the primary outcome analysis was repeated with the Bolck–Croon–Hagenaars (BCH) three-step method, which weights each observation by the inverse of the classification-error matrix and makes no distributional assumption about the outcome within classes [38,42]. Second, survey-weighted versions of the class membership and GenAI use models were estimated. The latent class measurement model and classification-error matrix were held fixed and weighted pseudo-likelihood estimation was combined with 1,000 bootstrap resamples. Third, the class membership covariate analysis was repeated using sex assigned at birth instead of gender, and the adjusted GenAI use models were re-estimated without gender-diverse students, so that they used the same sample as the model of class membership.

### Missing Data

Missingness across the nine latent class indicators was low, ranging from 0% to 4.6%. The highest proportion was observed for common mental disorder count (49/1,067; 4.6%), followed by social support (1.2%), psychosocial stress (1.0%), suicidality (0.9%), and care status (0.7%); all remaining indicators had less than 0.5% missingness. Rather than excluding respondents with incomplete indicator data, the LCA used maximum likelihood estimation based on available indicator responses, retaining all 1,067 students.

The primary GenAI use outcome had no missing values, as valid responses to this item were required for inclusion in the analytical sample. Missingness in the five adjustment covariates was also limited (23/1,067; 2.2%). Given this low proportion, adjusted analyses used complete cases without multiple imputation. The primary adjusted GenAI use model included 1,044 respondents, while the model examining covariates of class membership included 998 respondents. The latter additionally excluded 46 gender-diverse respondents because of sparse representation in the reference class, rather than missing data. To assess the robustness of findings to this exclusion, a sensitivity model substituting sex assigned at birth for gender was fitted, retaining 42 of the 46 gender-diverse respondents (n = 1,038). Gender-diverse respondents were retained in the primary adjusted GenAI use analysis. Weighted sensitivity analyses were restricted to survey completers with valid sampling weights (n = 1,050). Of these, 1,040 had complete covariate data for the adjusted GenAI use model, while 994 were eligible for the class-membership model after applying the same gender-related restriction as in the primary unweighted analysis.

Analyses were conducted in R version 4.6.1 [43]. Latent class models were estimated with the poLCA package (version 1.6.0.2) [33]. Data management used haven, dplyr and tidyr, and figures were produced with ggplot2. Random seeds were fixed for all model estimation and resampling procedures.

## Results

### Sample Characteristics

**Table 1** describes the analytical sample, overall and by past-year GenAI use for mental health. Two-thirds (67.7%) of the 1,067 respondents were women, 44.0% identified as Asian, and 63.2% were undergraduates. The sample showed a substantial clinical burden in terms of past-year prevalence of common mental disorders and impairment, including posttraumatic stress disorder (PTSD) (31.7%), major depressive disorder (18.7%), and eating disorder (18.8%). Approximately 30% reported suicidal ideation/attempt and 28.1% reported functional impairment. Fewer than one in three (32.9%) had received care, and another 22.7% felt they needed care but had not received it.

**Table 1.** Sample characteristics, overall and by past-year GenAI use for mental health or emotional support.

| **Characteristic** | **Overall<br>(N = 1067)** | **Users<br>(n = 269)** | **Non-users (n = 798)** | **% using GenAI** | **P value** |
|---|---|---|---|---|---|
| **Sociodemographic** |  |  |  |  |  |
| **Age group** |  |  |  |  | .010 |
| 16–20 | 354 (33.2) | 94 (35.2) | 260 (32.6) | 26.6 |  |
| 21–24 | 338 (31.7) | 90 (33.7) | 248 (31.1) | 26.6 |  |
| 25–29 | 177 (16.6) | 41 (15.4) | 136 (17.0) | 23.2 |  |
| 30–34 | 85 (8.0) | 28 (10.5) | 57 (7.1) | 32.9 |  |
| 35+ | 111 (10.4) | 14 (5.2) | 97 (12.2) | 12.6 |  |
| **Gender** |  |  |  |  | .131 |
| Man | 293 (27.9) | 68 (25.6) | 225 (28.7) | 23.2 |  |
| Woman | 711 (67.7) | 191 (71.8) | 520 (66.3) | 26.9 |  |
| Non-binary/Two-Spirit/Other | 46 (4.4) | 7 (2.6) | 39 (5.0) | 15.2 |  |
| **Race/ethnicity** |  |  |  |  | <.001 |
| White | 355 (33.4) | 58 (21.7) | 297 (37.3) | 16.3 |  |
| Hispanic | 23 (2.2) | 8 (3.0) | 15 (1.9) | 34.8 |  |
| Black | 23 (2.2) | 9 (3.4) | 14 (1.8) | 39.1 |  |
| First Nations, Inuit, Métis | 32 (3.0) | 7 (2.6) | 25 (3.1) | 21.9 |  |
| Asian | 468 (44.0) | 155 (58.1) | 313 (39.3) | 33.1 |  |
| Other (incl. multiracial) | 163 (15.3) | 30 (11.2) | 133 (16.7) | 18.4 |  |
| **Sexual orientation** |  |  |  |  | .158 |
| Heterosexual | 715 (68.1) | 189 (71.9) | 526 (66.8) | 26.4 |  |
| LGB | 228 (21.7) | 46 (17.5) | 182 (23.1) | 20.2 |  |
| Other (incl. not sure) | 107 (10.2) | 28 (10.6) | 79 (10.0) | 26.2 |  |
| **Immigrant status** |  |  |  |  | <.001 |
| Non-immigrant | 604 (56.6) | 122 (45.4) | 482 (60.4) | 20.2 |  |
| Immigrant | 463 (43.4) | 147 (54.6) | 316 (39.6) | 31.7 |  |
| **Student level** |  |  |  |  | .417 |
| Undergraduate | 674 (63.2) | 170 (63.2) | 504 (63.2) | 25.2 |  |
| Graduate | 271 (25.4) | 63 (23.4) | 208 (26.1) | 23.2 |  |
| Other | 122 (11.4) | 36 (13.4) | 86 (10.8) | 29.5 |  |
| **International student** |  |  |  |  | .004 |
| No | 824 (81.2) | 184 (74.8) | 640 (83.2) | 22.3 |  |
| Yes | 191 (18.8) | 62 (25.2) | 129 (16.8) | 32.5 |  |
| **Mental health** |  |  |  |  |  |
| **Major depressive disorder** | 198 (18.7) | 67 (25.1) | 131 (16.6) | 33.8 | .003 |
| **Generalized anxiety disorder** | 66 (6.3) | 20 (7.5) | 46 (5.8) | 30.3 | .394 |
| **Social anxiety disorder** | 213 (20.2) | 74 (28.1) | 139 (17.6) | 34.7 | <.001 |
| **Post-traumatic stress disorder** | 334 (31.7) | 109 (41.4) | 225 (28.4) | 32.6 | <.001 |
| **Eating disorder** | 198 (18.8) | 73 (27.5) | 125 (15.8) | 36.9 | <.001 |
| **Severe mental illness** | 124 (11.6) | 50 (18.7) | 74 (9.3) | 40.3 | <.001 |
| **Alcohol/substance use disorder** | 144 (13.5) | 44 (16.5) | 100 (12.5) | 30.6 | .121 |
| **Suicidal ideation or attempt** | 306 (28.9) | 96 (36.2) | 210 (26.5) | 31.4 | .003 |
| **Functional impairment** | 300 (28.1) | 104 (38.7) | 196 (24.6) | 34.7 | <.001 |
| **Psychosocial stress** | 549 (52.0) | 172 (64.9) | 377 (47.7) | 31.3 | <.001 |
| **Self-rated mental health** |  |  |  |  | .005 |
| Good or better | 624 (58.5) | 143 (53.2) | 481 (60.3) | 22.9 |  |
| Fair | 318 (29.8) | 80 (29.7) | 238 (29.8) | 25.2 |  |
| Poor | 125 (11.7) | 46 (17.1) | 79 (9.9) | 36.8 |  |
| **Treatment/care status** |  |  |  |  | <.001 |
| No need, no care | 470 (44.3) | 84 (31.5) | 386 (48.7) | 17.9 |  |
| Needed, not received | 241 (22.7) | 75 (28.1) | 166 (20.9) | 31.1 |  |
| Received care | 349 (32.9) | 108 (40.4) | 241 (30.4) | 30.9 |  |
| Digital help-seeking | 506 (47.6) | 170 (63.2) | 336 (42.3) | 33.6 | <.001 |
| **Social support** |  |  |  |  | <.001 |
| Low | 233 (22.1) | 85 (32.2) | 148 (18.7) | 36.5 |  |
| Moderate | 327 (31.0) | 84 (31.8) | 243 (30.8) | 25.7 |  |
| High | 494 (46.9) | 95 (36.0) | 399 (50.5) | 19.2 |  |
| Any recent adverse life experience | 618 (57.9) | 178 (66.8) | 440 (54.9) | 28.8 | .002 |

*Values are n (column %). "% using GenAI" is the row percentage: the proportion of students in each category who reported past-year GenAI use for mental health support (overall 25.2%). For single-row conditions it refers to students with that condition. Counts within a variable may not sum to the column total because of missing responses; percentages use non-missing responses.*

One in four students (25.2%) reported using a GenAI chatbot for mental health or emotional support in the past year. Compared with non-users, students reporting GenAI use had a higher prevalence of PTSD (41.4% vs 28.4%) and major depressive disorder (25.1% vs 16.6%), as well as severe mental illness (18.7% vs 9.3%). They also more frequently experienced severe functional impairment (38.7% vs 24.6%), psychosocial stress (64.9% vs 47.7%), and suicidal ideation/attempt (36.2% vs 26.5%). Of the 267 GenAI users with known care status, 59.6% (159/267) had received no professional care in the past year, including 28.1% (75/267) who felt they needed help but did not receive it.

### Latent Class Model Selection

A four-class solution was selected based on statistical fit (information criteria), classification quality and interpretability. Fit statistics for models with one to six classes are presented in **Table 2**. The BIC and aBIC were lowest for the four-class model and higher for the three- and five-class models. The BLRT favoured each model over the model with one fewer class up to five classes (four vs three classes, P=.002; five vs four classes, P=.014), but not six classes over five (P=.074). With 500 bootstrap samples, P=.002 is the smallest attainable value.

**Table 2.** Fit statistics for latent class models with k = 1 to 6 classes.

| **k** | **Log-likelihood** | **Parameters** | **BIC** | **aBIC** | **Entropy** | **Smallest class (%)** | **BLRT P value** |
|---|---|---|---|---|---|---|---|
| 1 | -6,854.1 | 12 | 13,791.9 | 13,753.8 | — | 100.0 | — |
| 2 | -6,261.8 | 25 | 12,697.9 | 12,618.5 | 0.767 | 41.0 | .002 |
| 3 | -6,168.5 | 38 | 12,602.0 | 12,481.3 | 0.805 | 24.9 | .002 |
| 4 | -6,107.8 | 51 | 12,571.3 | 12,409.3 | 0.728 | 16.2 | .002 |
| 5 | -6,088.1 | 64 | 12,622.5 | 12,419.2 | 0.747 | 7.7 | .014 |
| 6 | -6,070.4 | 77 | 12,677.8 | 12,433.2 | 0.784 | 4.9 | .074 |

*Note: BLRT P compares the model with k − 1 classes with the model with k classes; — = not applicable. aBIC: sample-size-adjusted Bayesian information criterion; BIC: Bayesian information criterion; BLRT: bootstrap likelihood ratio test.*

The additional class in the five-class model was relatively small (7.7% of the sample). Its average posterior probability of membership was 0.65, below the 0.70 guide, compared with 0.77 to 0.90 for the classes of the four-class model. The six-class model included a class of 4.9%. Relative entropy was 0.73 for the four-class model and between 0.75 and 0.81 for the three-, five- and six-class models, but it was not a primary selection criterion. We therefore selected the four-class model and retained the five-class model as an exploratory analysis.

The four-class solution was stable. The best log likelihood (−6,107.8) was reached in 497 of 500 random starts. Bivariate residuals were below 3.84 for 34 of 36 indicator pairs (median 0.28), indicating that local independence largely held. The exceptions were severe mental illness with alcohol or substance use disorder (8.91), reflecting the known co-occurrence of bipolar or psychotic symptoms with substance use, and care status with social support (3.85). In the five-class solution, the residual for care status and social support fell to 0.54.

### Latent Class Profiles

The four classes differed in clinical burden, treatment/care status, help-seeking, and psychosocial context as shown in **Figures 1** and **2**. Average posterior probabilities of membership in the assigned class were 0.90 (Low burden/no care), 0.80 (Mild burden/received care), 0.77 (Moderate burden/no care) and 0.90 (High burden/received care). The full class-conditional probabilities table is presented in the **Multimedia Appendix 2**. Class labels are shorthand for these profiles which are described below.

**Figure 1.**
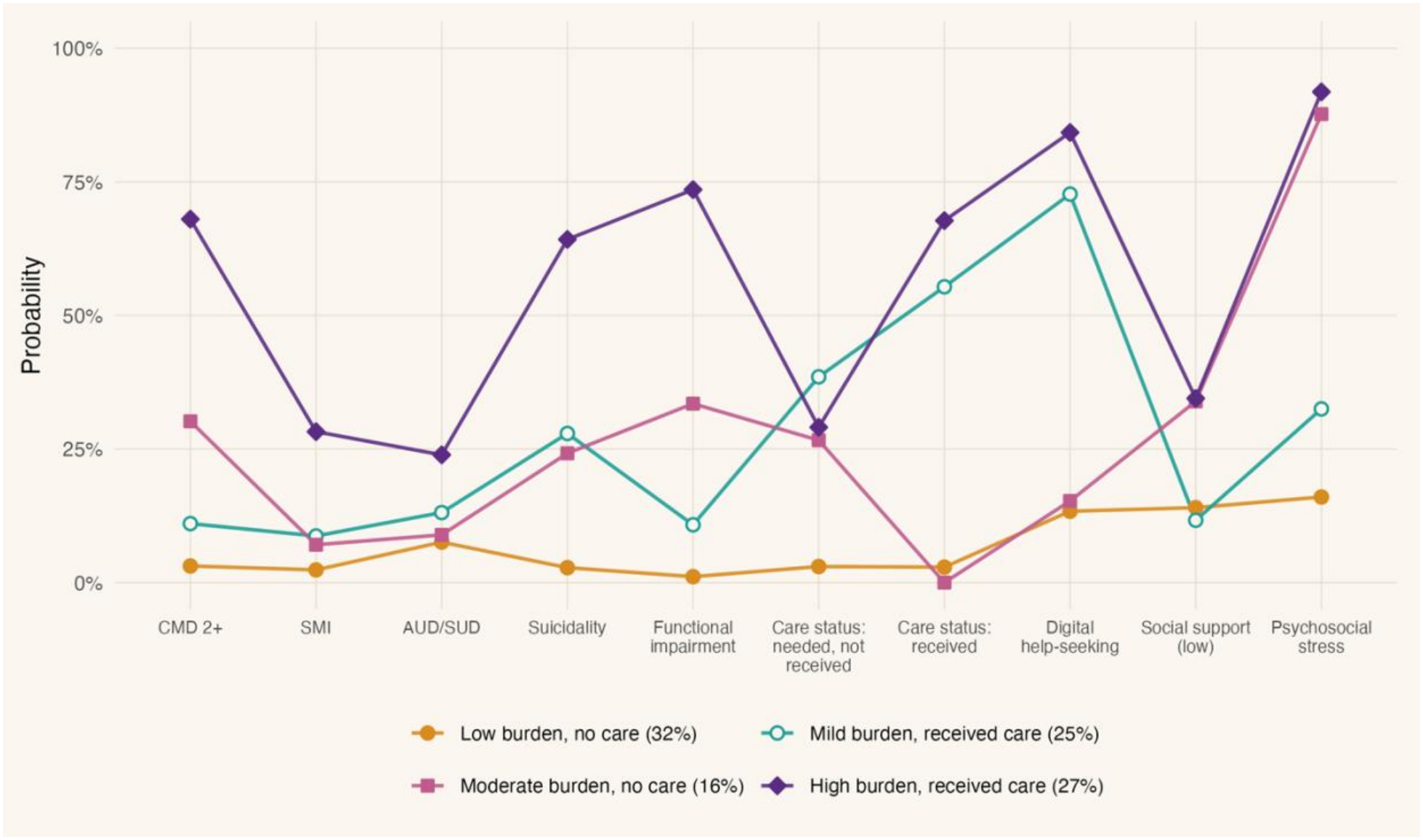
Latent class profiles (k = 4). Points show the probability of each indicator in each class. For three-level indicators, the plotted category is shown in the label.

**Figure 2.**
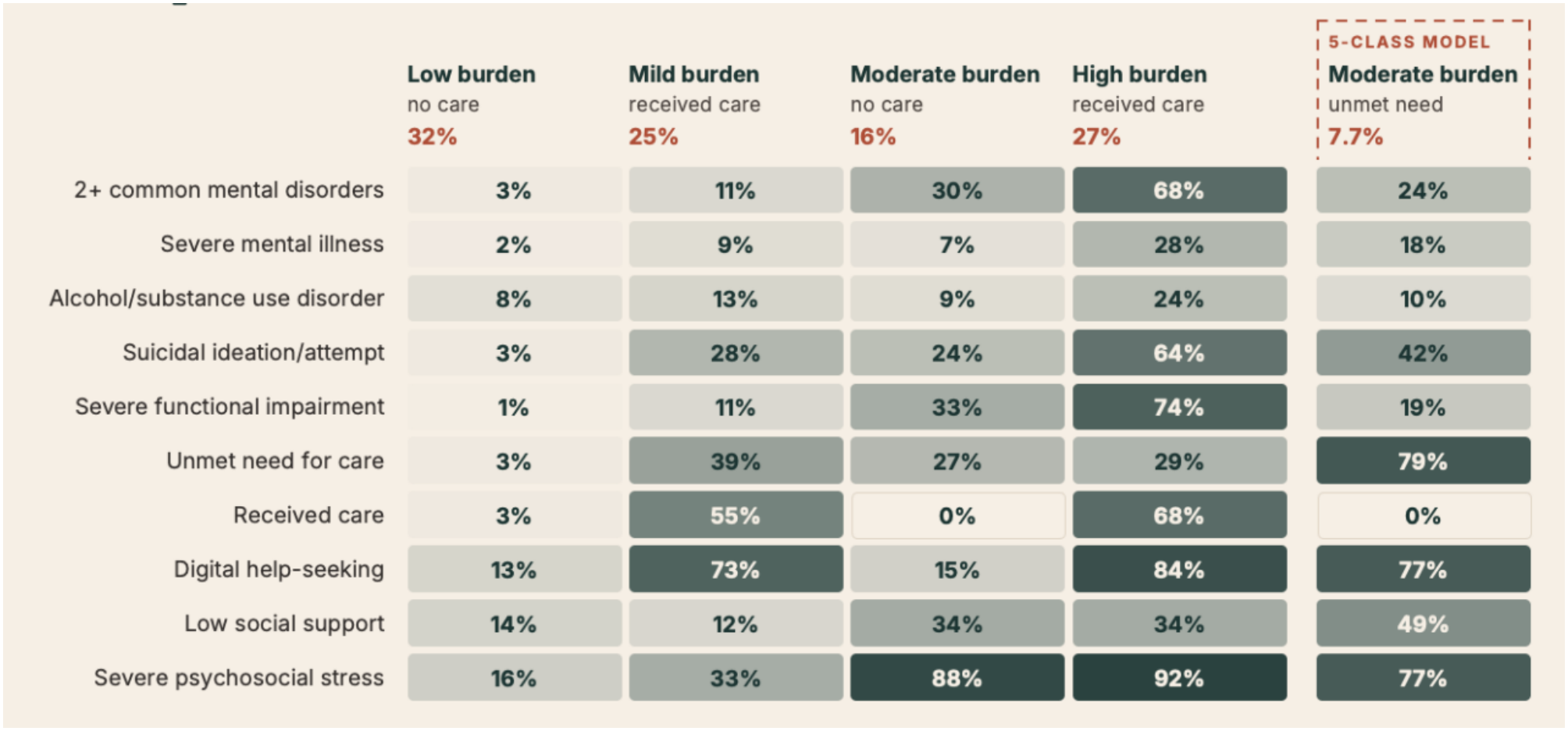
Probability of indicators within each latent class. *Columns 1 to 4 show the primary four-class model. The fifth column shows the additional class from the exploratory five-class model; its values are not directly comparable with the four-class columns, because the other classes change in size and composition in that model (**Multimedia Appendix 3**)*.

#### Class 1: Low burden/no care (32%)

This class exhibited minimal clinical burden, with only 3% having two or more common mental disorders and 16% experiencing severe psychosocial stress. Nearly all students (94%) reported neither perceived need for care nor treatment utilization. Digital help-seeking was uncommon (13%), while 56% reported high social support.

#### Class 2: Mild burden/received care (25%)

Despite relatively low clinical burden (11% with two or more common mental disorders), this class demonstrated substantial engagement with mental healthcare. An estimated 55% had received care, while 39% perceived a need for care without receiving it (unmet need). Digital help-seeking was common (73%), and most students reported high social support (58%).

#### Class 3: Moderate burden/no care (16%)

This class was characterized by appreciable clinical burden alongside low perceived need and minimal engagement with care. Approximately 30% had two or more common mental disorders, 33% experienced severe functional impairment, and 88% reported severe psychosocial stress. Almost none had received mental healthcare, although 27% perceived an unmet need. The majority (73%) reported no perceived need for care. Only 15% had previously sought digital help, while 34% reported low social support.

#### Class 4: High burden/received care (27%)

This class demonstrated the greatest clinical severity, with 68% having two or more common mental disorders, 64% reporting suicidal ideation or attempt, and 74% experiencing severe functional impairment. Severe psychosocial stress was nearly universal (92%). Most students had received mental healthcare (68%), while a further 29% perceived an unmet need for care. Digital help-seeking was highest in this class (84%).

**Figure 2** summarizes the four classes alongside an additional class identified in the exploratory five-class model (8%), which is characterized by unmet need for care and digital help-seeking. This class drew members from three of the four primary classes and is described in **Multimedia Appendix 3**.

### Characteristics Associated with Class Membership

Sociodemographic characteristics varied across the four latent classes (**Table 3**). Adjusted associations with class membership are presented in **Table 4** with Low burden/no care class as the reference. The Low burden/no care class had a relatively broad age distribution, with 34% aged 16–20 years. Most students were women (65%), heterosexual (84%), and undergraduates (62%). Half (50%) identified as Asian and 41% were immigrants.

**Table 3.** Characteristics of the four latent classes (N = 1,067)

| **Characteristic<br>n (%)** | **Low burden/no care (n=333)** | **Mild burden/received care (n=286)** | **Moderate burden/no care (n=170)** | **High burden /received care (n=278)** |
|---|---|---|---|---|
| **Age** |  |  |  |  |
| 16–20 | 114 (34) | 66 (23) | 90 (53) | 84 (30) |
| 21–24 | 104 (31) | 88 (31) | 40 (24) | 106 (38) |
| 25–29 | 53 (16) | 72 (25) | 15 (9) | 37 (13) |
| ≥30 | 62 (19) | 59 (21) | 24 (14) | 51 (18) |
| **Gender** |  |  |  |  |
| Woman | 214 (65) | 207 (73) | 103 (61) | 187 (68) |
| Man | 112 (34) | 61 (22) | 63 (38) | 57 (21) |
| Gender-diverse | 1 (<1) | 14 (5) | 2 (1) | 29 (11) |
| **Race/ethnicity** |  |  |  |  |
| White | 100 (30) | 131 (46) | 37 (22) | 87 (31) |
| Asian | 166 (50) | 94 (33) | 101 (60) | 107 (39) |
| Black | 11 (3) | 4 (1) | 3 (2) | 5 (2) |
| Hispanic | 3 (1) | 9 (3) | 2 (1) | 9 (3) |
| First Nations, Inuit, Métis | 5 (2) | 8 (3) | 4 (2) | 15 (5) |
| Other, including multiracial | 48 (14) | 39 (14) | 22 (13) | 54 (19) |
| **Sexual orientation** |  |  |  |  |
| Heterosexual | 274 (84) | 181 (64) | 130 (77) | 130 (47) |
| Lesbian, gay or bisexual | 29 (9) | 72 (25) | 26 (15) | 101 (37) |
| Other, including unsure | 22 (7) | 30 (11) | 12 (7) | 43 (16) |
| **Immigrant status** |  |  |  |  |
| Non-immigrant | 196 (59) | 161 (56) | 88 (52) | 159 (57) |
| Immigrant | 137 (41) | 125 (44) | 82 (48) | 119 (43) |
| **Student level** |  |  |  |  |
| Undergraduate | 206 (62) | 152 (53) | 128 (75) | 188 (68) |
| Graduate | 83 (25) | 93 (33) | 31 (18) | 64 (23) |
| Other | 44 (13) | 41 (14) | 11 (6) | 26 (9) |
| **Self-rated mental** health |  |  |  |  |
| Good/better | 292 (88) | 188 (66) | 89 (52) | 55 (20) |
| Fair/poor | 41 (12) | 98 (34) | 81 (48) | 223 (80) |
| **Barriers to care**, n/N (%) |  |  |  |  |
| Structural barriers, | 1/2 | 104/120 (87) | 37/41 (90) | 78/81 (96) |
| Stigma | 1/2 | 54/120 (45) | 26/41 (63) | 55/80 (69) |
| Preference for self-management | 1/2 | 97/120 (81) | 36/41 (88) | 63/80 (79) |

**Note:** *Values are n (%) unless otherwise indicated. Class membership was based on modal posterior assignment. Percentages were calculated using available responses and may not total 100% because of rounding or missing data. Barriers to care were assessed only among students who reported a perceived need for mental healthcare but had not received care in the preceding 12 months.*

**Table 4.** Covariates of latent class membership.

| **Covariate** | **Mild burden/received care** | **Moderate burden/no care** | **High burden/received care** |
|---|---|---|---|
| Age 21–24 | 1.42 (0.79–2.75) | 0.40 (0.18–0.73)* | 1.23 (0.74–2.00) |
| Age 25–29 | 3.02 (1.64–6.60)* | 0.26 (0.04–0.63)* | 0.84 (0.42–1.72) |
| Age 30+ | 1.62 (0.81–3.48) | 0.48 (0.18–0.99)* | 1.24 (0.71–2.24) |
| Man | 0.42 (0.22–0.71)* | 1.28 (0.73–2.30) | 0.56 (0.35–0.87)* |
| Asian | 0.29 (0.16–0.51)* | 1.77 (0.84–4.79) | 0.82 (0.48–1.42) |
| Other race | 0.53 (0.28–0.99)* | 1.25 (0.51–3.57) | 1.25 (0.71–2.31) |
| Sexual minority | 3.09 (1.82–5.81)* | 1.63 (0.65–3.60) | 5.71 (3.74–9.88)* |
| Immigrant | 1.89 (1.13–3.07)* | 1.39 (0.79–2.50) | 1.36 (0.88–2.16) |

*Note: Relative risk ratios (95% CI) compared with the Low burden/no care class, ML three-step (n = 998). Reference categories: age 16–20, woman, White, heterosexual, non-immigrant. "Other race" combines Black, Hispanic, First Nations, Inuit or Métis, and other or multiracial students, grouped because of small numbers. Gender-diverse students were excluded from this model and are described in Table 3. \* 95% CI (1,000 fixed-measurement bootstraps) excludes 1.*

The Mild burden/received care class had the oldest age distribution (46% aged ≥25 years) and the highest proportions of women (73%), White students (46%), and graduate students (33%). Membership of the class was associated with being aged 25 to 29 (RRR 3.02, 95% CI 1.64-6.60), identifying as a sexual minority (RRR 3.09, 95% CI 1.82-5.81) and being an immigrant (RRR 1.89, 95% CI 1.13-3.07). Conversely, men (RRR 0.42, 95% CI 0.22–0.71) and Asian students (RRR 0.29, 95% CI 0.16–0.51) were less likely to belong to this class.

The Moderate burden/no care class was the youngest, with 53% aged 16–20 years and 75% enrolled as undergraduates. It also had the highest proportion of Asian students (60%). Compared with students aged 16 to 20 years, those aged 21 to 24 (RRR 0.40, 95% CI 0.18-0.73), 25 to 29 (RRR 0.26, 95% CI 0.04-0.63) and 30 or older (RRR 0.48, 95% CI 0.18-0.99) were less likely to belong to this class. Although Asian students were proportionally overrepresented, the adjusted association was not statistically significant (RRR 1.77, 95% CI 0.84–4.79).

The High burden/received care class had the highest proportions of lesbian, gay, or bisexual students (37%), and students reporting another non-heterosexual identity (16%), and gender-diverse students (11%). Sexual minority identity was strongly associated with membership in this class (RRR 5.71, 95% CI 3.74–9.88), while men were less likely than women to belong to it (RRR 0.56, 95% CI 0.35–0.87).

### GenAI Use for Mental Health Across Latent Classes

Past-year GenAI use differed significantly across the four latent classes after adjustment for age, gender, race/ethnicity, sexual orientation, and immigrant status (χ²[3] = 64.4; P<.001). Adjusted prevalence was lowest in the Low burden/no care class (11.5%, 95% CI 7.5%–15.7%), followed by Moderate burden/no care (20.8%, 95% CI 12.7%–30.0%), Mild burden/received care (28.8%, 95% CI 21.5%–36.2%), and High burden/received care (41.6%, 95% CI 35.1%–48.3%). **Figure 3** shows the adjusted estimates for the four-class model, as well as the five-class model which is described later. Adjusted and unadjusted estimates with their 95% confidence intervals are shown in **Multimedia Appendix 4**.

**Figure 3.**
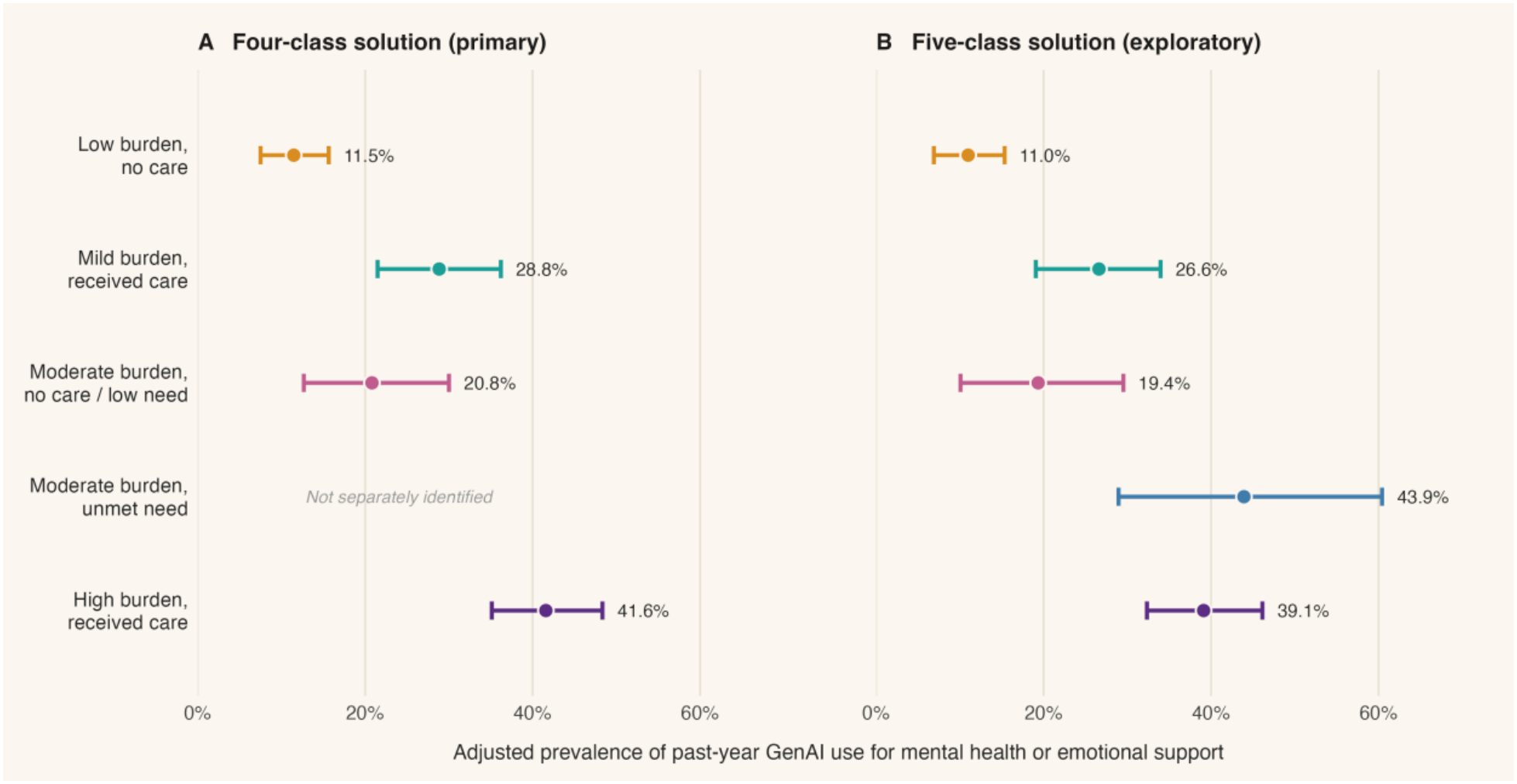
Past-year GenAI use prevalence across latent classes. (A) Four-class solution (primary analysis). (B) Five-class solution (exploratory analysis). *Points show ML three-step estimates adjusted for age, gender (three categories), race/ethnicity, sexual orientation and immigrant status (n = 1,044); bars show 95% confidence intervals from 1,000 fixed-measurement bootstraps. The moderate burden class without care is labelled ‘no care’ in the four-class solution and ‘low need’ in the five-class solution. ‘Need’ refers to perceived need for professional care*.

After Holm adjustment for multiple comparisons, GenAI use was significantly higher in the High burden/received care class than in the Low burden/no care class (prevalence difference [PD] = 30.1 percentage points, 95% CI 22.4–37.4; P<.001), Moderate burden/no care class (PD = 20.8, 95% CI 8.7–32.3; P=.002), and Mild burden/received care class (PD = 12.7, 95% CI 2.5–23.0; P=.046). Use was also higher in the Mild burden/received care class than in the Low burden/ no care class (PD = 17.4, 95% CI 8.5–26.3; P<.001). Although adjusted GenAI use was higher in the Moderate burden/no care class than in the Low burden/no care class (20.8% vs 11.5%), the difference was imprecisely estimated and did not reach statistical significance after correction (PD 9.3 percentage points, 95% CI −0.6 to 20.2; Holm-adjusted P=.158). The difference between the Moderate- and Mild-burden classes was also not statistically significant. Lifetime GenAI use demonstrated a similar pattern (adjusted prevalence: low burden 15.0%, mild burden 31.7%, moderate burden 31.2%, high burden 47.9%; omnibus χ²₃=68.3, P<.001).

Among GenAI users, the proportion who had neither received care in the past year nor sought help online was 79% (37/47) in the Low burden/no care class, 9% (7/76) in the Mild burden/received care class, 84% (37/44) in the Moderate burden/no care class and 2% (2/102) in the High burden/received care class.

### Purpose, Frequency, and Perceived Impact Among GenAI Users

Exploratory analyses examined differences in purposes of GenAI use among past-year users (n = 268 with valid purpose responses). Every class had at least 30 users, so all secondary outcomes were tested as planned (past-year users by assigned class: 47, 76, 44 and 102). Coping was the most commonly reported purpose across classes (66.4%–76.6%), with no significant between-class differences (Benjamini–Hochberg-adjusted P=.814) (**Multimedia Appendix 5**). It was the most common purpose in every class except the High burden/received care class, where informational use was reported about as often (71.3% vs 71.1%). Informational use (49.2%-71.3%) and emotional support (35.0%-58.6%) were highest in the High burden/received care class, but neither differed significantly across classes after Benjamini-Hochberg correction (P=.11 and P=.13).

In contrast, use of GenAI as a supplement or substitute for therapy differed significantly across classes (Benjamini–Hochberg-adjusted P=.002). This purpose was reported by an estimated 53.0% (95% CI 42.6%–64.0%) of users in the High burden/received care class, compared with 18.1% (95% CI 6.0%–31.6%) in the Low-burden class. The difference was 34.9 percentage points (95% CI 19.2–50.9; Holm-adjusted P<.001). Other pairwise differences were not statistically significant after correction. Because the question item combined use as supplement or alternative to therapy, we present descriptively the past-year treatment status of these 101 students who endorsed this purpose. About half (51%) had received care in the past year, while 49% had not, including 28% who felt they needed care but did not receive it. In the High burden class, 37 of the 52 students who used GenAI this way had received care, 29 reported suicidal ideation/attempt and 20 screened positive for bipolar disorder or psychosis (**Multimedia Appendix 5**).

Regular GenAI use (at least monthly) was most common in the High burden/received care class (48.8%), compared with approximately 30%–32% in the other classes; however, the overall difference was not statistically significant (P=.103). Among lifetime users with available responses (n = 325), approximately three-quarters across all four classes reported a positive perceived impact on their mental health (72.2%–77.0%), with no significant differences between classes (P=.951).

### Sensitivity Analyses

The estimates of GenAI use by class were generally robust to the estimation method, survey weighting and inclusion differences. Adjusted class-specific GenAI prevalence estimates obtained using the Bolck–Croon–Hagenaars method closely approximated those from the primary maximum-likelihood three-step models. Adjusted use was 11.4%, 29.3%, 20.7% and 42.2% in the low-, mild-, moderate- and high-burden classes (**Multimedia Appendix 6**). With survey weights, it was 11.1%, 29.6%, 23.1% and 42.1%, within 2.2 percentage points of the primary estimates and preserving the overall pattern (χ²[3] = 54.9; P<.001) (**Multimedia Appendix 7**). In the weighted class-membership model (n=994), most associations kept their direction and size. Three borderline estimates changed: Asian students were more likely to belong to the Moderate burden/no care class (RRR 2.36, 95% CI 1.07–6.93); only age 25 to 29 remained significant; and other race was no longer associated with the Mild burden/received care class (RRR 0.66, 95% CI 0.33–1.21) (**Multimedia Appendix 7**). Substituting sex assigned at birth for gender in the class-membership model, thereby including 42 of the 46 gender-diverse students, left all estimates in the same direction and of similar size. Sensitivity analyses excluding gender-diverse students from the adjusted GenAI use model changed class-specific estimates by no more than 1.5 percentage points.

## Discussion

### Principal Findings

To our knowledge, this is the first person-centered analysis to examine how general-purpose GenAI use for mental health support maps onto multidimensional profiles of psychiatric burden, perceived need, and care engagement among university students. We identified four latent classes defined by psychiatric burden, help-seeking, and treatment status. GenAI use for mental health support differed clearly across them, ranging from 11.5% in the Low burden/no care class to 41.6% in the High burden/received care class. The Mild burden/received care class, most of whom had sought care, used GenAI at least as often as the Moderate burden/no care class (28.8% vs 20.8%), despite carrying less burden. Our findings extend earlier research linking GenAI use for mental health to symptoms in general populations [44,45] and among students [12,16], by locating users along the help-seeking pathway. These findings suggest that GenAI use depends not on symptoms alone, but on how they combine with multimorbidity, impairment, perceived need and treatment status.

### Comparison With Prior Work

Help-seeking is commonly described as a pathway from recognizing a problem and deciding to seek help to choosing a source of help and reaching care or accessing support [[46–48]. GenAI use was present at every point along this pathway, from students without a perceived need for care to those with unmet need and those already in treatment. Its extent, however, varied between classes, and these differences appeared to reflect help-seeking orientation as much as clinical burden. For instance, despite lower burden, the Mild burden class showed more help-seeking on every measure than the Moderate burden class. More had received care (55% vs 0%), more recognized an unmet need (39% vs 27%) and more had sought help online (73% vs 15%). Research suggests that young people who have sought help before tend to seek it again and to also use online resources [49,50]. These different help-seeking patterns help explain why students in the Mild burden class used GenAI at least as often as the Moderate burden class despite carrying less mental health burden. GenAI may therefore be acting as a new, informal source of support, extending an existing readiness to seek help into another channel, alongside or in place of formal care.

Most GenAI use took place outside professional care, with about 60% of users receiving no care in the past year, including 28% who reported an unmet need for help. Similarly, a large UK survey found that over half (54%) of adolescent GenAI users had not accessed formal services during the previous year [10]. The LCA findings helped clarify who some of these untreated users were. In the only class with considerable burden but largely outside care (the Moderate burden/no care class), roughly one in five used GenAI, and the vast majority (84%) of these users had neither received care nor sought help online. Although most students in this class reported no need for care, 43% of those students rated their mental health as fair or poor. Low perceived need and a preference to handle problems alone are among the main reasons why students do not seek care despite having a positive diagnostic screen [2,4]. GenAI may appeal to these students because using it lets them cope on their own, often without others knowing. A US study found that two in three adolescents who use AI for mental health advice had not disclosed such use to anyone [8]. However, relying on GenAI outside conventional care could increase the risks associated with affective AI use without them being identified and assessed by a professional. GenAI chatbots tend to be sycophantic and could reinforce distorted beliefs and delusional thinking [15,51,52]. Heavier use has also been linked with emotional dependence, and for students who use it in isolation, GenAI may reinforce avoidance of human help and problematic use [53]. Conversely, GenAI could also serve as a gateway into care if chatbots recognize distress and guide users towards appropriate support resources [45].

The five-class solution adds detail to the picture of students outside care. It retained the four primary classes, with adjusted GenAI use within 2.5 percentage points of the primary estimates, and identified a second, smaller Moderate burden class (7.7%). The two moderate burden classes suggest two routes to being outside care. Students in the Moderate burden/low need class carried substantial burden but mostly did not report a need for care (81%) and rarely sought help online (2%). Students in the Moderate burden/unmet need class mostly reported unmet need (79%), had sought help online (77%) and had the lowest social support of any class. Their adjusted GenAI use (43.9%) was the highest point estimate in the model, similar to that of the High burden class (39.1%) and well above that of the Moderate burden/low need class (19.4%). These students fit the help-seeking orientation described above: they recognize a need, look for help and, in the absence of care, many appear to turn to GenAI. Low social support may strengthen the appeal of GenAI. Seeking emotional support from AI has been linked with loneliness in emerging studies [10,11,54], and our earlier study found lower GenAI use among students with more social support or in romantic relationships[13]. However, as the five-class model is exploratory, its interpretations should be treated with caution and considered hypothesis-generating.

Purposes of GenAI use were broadly similar across classes, although use became more therapy-like as clinical burden rose. About half of the students who used GenAI this way had received care in the past year, and the other half had not. Therapy-like use was most common in the High burden class, where many of these students reported severe suicidal ideation or screened positive for bipolar disorder or psychosis. This pattern is concerning because AI chatbots unreliably recognize suicide risk and respond least consistently when risk is intermediate or ambiguous [14,55]. They can also show more stigma towards some conditions like psychosis and substance use [56]. For students in care, clinicians should ask about chatbot use and address risks, as the American Psychological Association now recommends [57]. For students outside care, the safety of these interactions rests largely on how the chatbots themselves respond to risk. This highlights the need for further research examining psychological risks of GenAI which can inform proportionate evidence-based regulation. Although three-quarters of users in every class, including the High burden class, reported a positive impact, perceived benefit does not establish clinical effect or safety. GenAI chatbots are relational, personalized and can display empathy, which could explain the positive impact rates.

Class membership reflected known patterns of help-seeking, which help contextualize these findings. Students in the care-engaged Mild burden class were older and more often women or identified as a sexual minority. A meta-analysis shows that among students with mental health problems, women and sexual minority students are more likely to receive treatment [6]. A Canadian study across four universities found the same, with these differences arising mainly from higher perceived need [58]. Older students may also be more settled at university and better able to find and use services. Younger students, by contrast, made up most of the untreated Moderate burden class. Asian students were less likely to be in the care-engaged Mild burden class and, in the weighted analysis, more likely to be in the Moderate burden/no care class, consistent with lower treatment receipt among Asian students [6,59]. Among adolescent AI users in England, Asian students were also more likely to report unmet need [10]. Sexual minority and gender-diverse students were concentrated in the care-engaged High burden class, in line with higher burden and service utilization observed among these students [6,58,60].

### Strengths and Limitations

This study has several strengths including the use of a probability-based sample and validated psychiatric screening measures. The LCA modelling approach corrected for classification error, and results were consistent across an alternative estimation method and survey-weighted analyses. However, a few limitations should also be considered. First, the design was cross-sectional; hence, the direction of associations cannot be established. Second, the adjusted response rate was 21.5%, and although post-stratification weights were incorporated in the weighted sensitivity analyses, nonresponse bias cannot be excluded. Third, Black, Hispanic, Indigenous, and multiracial students were combined into one category because of small numbers, which may mask differences between these groups. Fourth, estimates for the Moderate burden class were imprecise because it was the smallest and least reliably classified class. Its higher GenAI use relative to the Low burden class could therefore not be confirmed after adjustment.

## Conclusion

GenAI use for mental health support differed across student profiles, jointly shaped by psychiatric burden, help-seeking, and treatment status. Most users had received no professional care in the past year, and for some distressed students outside care, GenAI may be standing in for care they are not receiving. General-purpose AI chatbots have thus become part of help-seeking without the safeguards or oversight that care usually carries. Future research should examine the longitudinal impacts of this use, especially among those not in care. Evidence-based standards are also needed to guide how GenAI tools recognize and manage risks.

## Supporting information

STROBE Checklist

CHERRIES Checklist

Multimedia Appendix 1-7

## Data Availability

All data produced in the present study are available upon reasonable request to the authors.

## Acknowledgments

LO acknowledges doctoral-level training support from the Canadian Institutes of Health Research through the Artificial Intelligence for Public Health (AI4PH) Training Platform, Canadian Behavioural Interventions and Trials Network (CBITN), and the Health Systems Impact Fellowship (HSIF). The funding bodies had no role in the design of the study; collection, analysis, or interpretation of data; or the writing of the manuscript. The authors thank the students who participated in the WMH-ICS Canada survey and the WMH-ICS Canada team.

## Generative AI Use

Claude Opus 5.5 (Anthropic; medium effort setting) was used for language editing (to suggest revisions to wording and structure based on clarity and conciseness), and to format the manuscript to journal requirements. The authors reviewed, revised or rejected all suggestions and take full responsibility for all content of the manuscript.

## Data Availability

The data sets analyzed during this study are not publicly available because of participant privacy and the terms of ethics approval but are available from the corresponding author on reasonable request, subject to approval by the University of British Columbia Behavioural Research Ethics Board.

## Authors’ Contributions

CRediT roles: LO: Conceptualization, Methodology, Investigation, Formal analysis, Writing – original draft, Writing – review & editing. RJM: Investigation, Writing – review & editing. DVV: Investigation, Supervision.

## Abbreviations

aBIC: sample-size-adjusted Bayesian information criterion
AAPOR: American Association for Public Opinion Research
AI: artificial intelligence
BCH: Bolck-Croon-Hagenaars
BIC: Bayesian information criterion
BLRT: bootstrap likelihood ratio test
CHERRIES: Checklist for Reporting Results of Internet E-Surveys
CIDI: Composite International Diagnostic Interview
CMD: common mental disorder
GAD: generalized anxiety disorder
GenAI: generative artificial intelligence
LCA: latent class analysis
LGB: lesbian, gay, or bisexual
LL: log likelihood
MDD: major depressive disorder
ML: maximum likelihood
PD: prevalence difference
PTSD: posttraumatic stress disorder
RRR: relative risk ratio
SAD: social anxiety disorder
SMI: severe mental illness
STROBE: Strengthening the Reporting of Observational Studies in Epidemiology
TCPS 2: Tri-Council Policy
Statement: Ethical Conduct for Research Involving Humans
WHO: World Health Organization
WMH-ICS: World Mental Health International College Student

## Multimedia Appendices

**Multimedia Appendix 1:** Generative AI use questions added to the WMH-ICS survey.

**Multimedia Appendix 2:** Class sizes and class-conditional probabilities in the four-class model.

**Multimedia Appendix 3:** Exploratory five-class solution: description, latent class profiles, class-conditional probabilities, and generative AI use by class.

**Multimedia Appendix 4:** Unadjusted and adjusted prevalence of past-year generative AI use across latent classes, by analytical sample.

**Multimedia Appendix 5:** Purposes, frequency, and perceived impact of generative AI use across latent classes, and care status of students using generative AI as a therapy supplement or substitute.

**Multimedia Appendix 6:** Generative AI use across latent classes: maximum likelihood three-step vs Bolck-Croon-Hagenaars three-step estimates.

**Multimedia Appendix 7:** Survey-weighted sensitivity analyses: generative AI use by class and covariates of class membership.

**Multimedia Appendix 8:** STROBE checklist.

**Multimedia Appendix 9:** CHERRIES checklist.

## References

1. Auerbach RP, Mortier P, Bruffaerts R, Alonso J, Benjet C, Cuijpers P, Demyttenaere K, Ebert DD, Green JG, Hasking P, Murray E, Nock MK, Pinder-Amaker S, Sampson NA, Stein DJ, Vilagut G, Zaslavsky AM, Kessler RC, WHO WMH-ICS Collaborators. WHO World Mental Health Surveys International College Student Project: Prevalence and distribution of mental disorders. J Abnorm Psychol 2018 Oct;127(7):623–638. PMID:30211576

2. Zhao R, Amanvermez Y, Pei J, Castro-Ramirez F, Rapsey C, Garcia C, Ebert DD, Haro JM, Fodor LA, David OA, Rankin O, Chua SN, Martínez V, Bruffaerts R, Kessler RC, Cuijpers P. Research Review: Help-seeking intentions, behaviors, and barriers in college students – a systematic review and meta-analysis. Journal of Child Psychology and Psychiatry 2025;66(10):1593–1605. doi: 10.1111/jcpp.14145

3. Bruffaerts R, Mortier P, Auerbach RP, Alonso J, Hermosillo De la Torre AE, Cuijpers P, Demyttenaere K, Ebert DD, Green JG, Hasking P, Stein DJ, Ennis E, Nock MK, Pinder-Amaker S, Sampson NA, Vilagut G, Zaslavsky AM, Kessler RC. Lifetime and 12-month treatment for mental disorders and suicidal thoughts and behaviors among first year college students. Int J Methods Psychiatr Res 2019 Jan 20;28(2):e1764. PMID:30663193

4. Ebert DD, Mortier P, Kaehlke F, Bruffaerts R, Baumeister H, Auerbach RP, Alonso J, Vilagut G, Martínez KU, Lochner C, Cuijpers P, Kuechler A, Green J, Hasking P, Lapsley C, Sampson NA, Kessler RC, On behalf of the WHO World Mental Health—International College Student Initiative collaborators. Barriers of mental health treatment utilization among first-year college students: First cross-national results from the WHO World Mental Health International College Student Initiative. Int J Methods Psych Res 2019 June;28(2):e1782. doi: 10.1002/mpr.1782

5. Olisaeloka L, Valencia EJ, Musengimana G, Vigo D, Karim E. Intersectional disparities in mental healthcare utilization by sex and race/ethnicity among US adults: An NHANES study. PLOS Glob Public Health 2025 Oct 13;5(10):e0004682. doi: 10.1371/journal.pgph.0004682

6. Pei J, Amanvermez Y, Vigo D, Puyat J, Kessler RC, Mortier P, Bruffaerts R, Rankin O, Chua SN, Martínez V, Rapsey C, Fodor LA, David OA, Garcia C, Cuijpers P. Sociodemographic Correlates of Mental Health Treatment Seeking Among College Students: A Systematic Review and Meta-Analysis. Psychiatr Serv 2024 June 1;75(6):556–569. PMID:38291886

7. McBain RK, Bozick R, Diliberti M, Zhang LA, Zhang F, Burnett A, Kofner A, Rader B, Breslau J, Stein BD, Mehrotra A, Pines LU, Cantor J, Yu H. Use of Generative AI for Mental Health Advice Among US Adolescents and Young Adults. JAMA Netw Open 2025 Nov 7;8(11):e2542281. doi: 10.1001/jamanetworkopen.2025.42281

8. McBain RK, Cantor JH, Breslau J, Diliberti M, Zhang LA, Zhang F, Burnett A, Kofner A, Rader B, Pataranutaporn P, Stein BD, Mehrotra A, Yu H. AI Chatbot Use and Disclosure for Mental Health Among US Adolescents and Young Adults. JAMA Pediatr 2026 Aug 1;180(8):884. doi: 10.1001/jamapediatrics.2026.2015

9. Lambert J, Marshall N, Loades M, Gjersoe N, Thomas G, Linton M-J. Generative AI Use for Mental Health Support Among Students at a UK University: Cross-Sectional Study. JMIR Mental Health JMIR Publications Inc., Toronto, Canada; 2026 Nov 23;13(1):e96196. doi: 10.2196/96196

10. Okechukwu H, Bear H, Fazel M, Soneson E. General-purpose AI as a source of mental health support amongst 24,000 adolescents in England. npj Mental Health Res Nature Publishing Group; 2026 Oct 27;5(1):55. doi: 10.1038/s44184-026-00254-x

11. Bonnesen K, Krygsman A, Hobson S, Korczak D, Vaillancourt T. Affective Generative Artificial Intelligence Use and Youth Mental Health. JAMA Pediatr 2026 Nov 1;180(11):1260–1267. doi: 10.1001/jamapediatrics.2026.3904

12. Olisaeloka L, Munthali RJ, Vigo DV. Generative AI Use for Mental Health Support: Trends, Correlates, and Outcomes Among Canadian Students. In Review; 2026. doi: 10.21203/rs.3.rs-10810391/v1

13. Olisaeloka L, Munthali RJ, Vigo DV. Generative AI Use for Mental Health Support: Patterns, Correlates, and Impact among Canadian Students. medRxiv; 2026. p. 2026.08.03.26359623. doi: 10.64898/2026.08.03.26359623

14. Kelly DA, Franz PJ, Guttman A, Sleiman M, Dorsky J, Singh H, Appel W, Wyatt SM, Low DM, Stirman SW, Khazanov GK. Generative AI Chatbot Responses to Suicide and Self-Harm: Systematic Review. Journal of Medical Internet Research JMIR Publications Inc., Toronto, Canada; 2026 Nov 26;28(1):e103517. doi: 10.2196/103517

15. Olisaeloka L, Nunez J-J, Vigo DV, Ng R. Artificial intelligence (AI) psychosis: mechanisms, clinical risks and safety considerations in generative AI chatbots. BJPsych open 2026 July;12(4):e160. doi: 10.1192/bjo.2026.12021

16. Liu CH, Yip T. College Students’ Trust in Generative AI for Mental Health. PS 2026 July 30;appi.ps.20260116. doi: 10.1176/appi.ps.20260116

17. Lanza ST. Latent Class Analysis for Developmental Research. Child Dev Perspect 2016 Mar;10(1):59–64. PMID:31844424

18. Nylund-Gibson K, Choi AY. Ten frequently asked questions about latent class analysis. Translational Issues in Psychological Science 2018 Dec;4(4):440–461. doi: 10.1037/tps0000176

19. Weller BE, Bowen NK, Faubert SJ. Latent Class Analysis: A Guide to Best Practice. Journal of Black Psychology SAGE Publications Inc; 2020 May 1;46(4):287–311. doi: 10.1177/0095798420930932

20. Tomczyk S, Schomerus G, Stolzenburg S, Muehlan H, Schmidt S. Who is seeking whom? A person-centred approach to help-seeking in adults with currently untreated mental health problems via latent class analysis. Soc Psychiatry Psychiatr Epidemiol 2018 Aug 1;53(8):773–783. doi: 10.1007/s00127-018-1537-7

21. Munthali RJ, Richardson CG, Pei J, Westenberg JN, Munro L, Auerbach RP, Prescivalli AP, Vereschagin M, Clarke QK, Wang AY, Vigo D. Patterns of anxiety, depression, and substance use risk behaviors among university students in Canada. Journal of American College Health Taylor & Francis; 2025 May 28;73(5):2267–2277. PMID:37943497

22. Jones LB, Judkowicz C, Hudec KL, Munthali RJ, Prescivalli AP, Wang AY, Munro L, Xie H, Pendakur K, Rush B, Gillett J, Young M, Singh D, Todorova AA, Auerbach RP, Bruffaerts R, Gildea SM, McKechnie I, Gadermann A, Richardson CG, Sampson NA, Kessler RC, Vigo DV. The World Mental Health International College Student Survey in Canada: Protocol for a Mental Health and Substance Use Trend Study. JMIR Res Protoc 2022 July 29;11(7):e35168. PMID:35696337

23. Cuijpers P, Auerbach RP, Benjet C, Bruffaerts R, Ebert D, Karyotaki E, Kessler RC. The World Health Organization World Mental Health International College Student initiative: An overview. International Journal of Methods in Psychiatric Research 2019;28(2):e1761. doi: 10.1002/mpr.1761

24. The American Association for Public Opinion Research. Standard definitions: Final dispositions of case codes and outcome rates for surveys. 10th ed. AAPOR. 2023. Available from: https://aapor.org/wp-content/uploads/2024/03/Standards-Definitions-10th-edition.pdf [accessed Apr 14, 2025]

25. Elm E von, Altman DG, Egger M, Pocock SJ, Gøtzsche PC, Vandenbroucke JP. Strengthening the reporting of observational studies in epidemiology (STROBE) statement: guidelines for reporting observational studies. BMJ British Medical Journal Publishing Group; 2007 Oct 18;335(7624):806–808. PMID:17947786

26. Eysenbach G. Improving the Quality of Web Surveys: The Checklist for Reporting Results of Internet E-Surveys (CHERRIES). J Med Internet Res 2004 Sept 29;6(3):e34. doi: 10.2196/jmir.6.3.e34

27. World Medical Association. World Medical Association Declaration of Helsinki: ethical principles for medical research involving human subjects. JAMA 2013 Nov 27;310(20):2191–2194. PMID:24141714

28. Tri-Council Policy Statement: Ethical Conduct for Research Involving Humans – TCPS 2 (2022). 2023. Available from: https://ethics.gc.ca/eng/policy-politique_tcps2-eptc2_2022.html [accessed June 26, 2025]

29. Andersen RM. Revisiting the behavioral model and access to medical care: does it matter? J Health Soc Behav 1995 Mar;36(1):1–10. PMID:7738325

30. WHO World Mental Health Survey Consortium. Prevalence, Severity, and Unmet Need for Treatment of Mental Disorders in the World Health Organization World Mental Health Surveys. JAMA 2004 June 2;291(21):2581. doi: 10.1001/jama.291.21.2581

31. Berzofsky ME, Biemer PP, Kalsbeek WD. Local Dependence in Latent Class Analysis of Rare and Sensitive Events. Sociological Methods & Research 2014 Feb;43(1):137–170. doi: 10.1177/0049124113506407

32. Oberski DL. Beyond the number of classes: separating substantive from non-substantive dependence in latent class analysis. Adv Data Anal Classif 2016 June;10(2):171–182. doi: 10.1007/s11634-015-0211-0

33. Linzer DA, Lewis JB. **poLCA** : An *R* Package for Polytomous Variable Latent Class Analysis. J Stat Soft 2011;42(10). doi: 10.18637/jss.v042.i10

34. Nylund KL, Asparouhov T, Muthén BO. Deciding on the Number of Classes in Latent Class Analysis and Growth Mixture Modeling: A Monte Carlo Simulation Study. Structural Equation Modeling: A Multidisciplinary Journal 2007 Oct 23;14(4):535–569. doi: 10.1080/10705510701575396

35. Nagin DS. Group-Based Modeling of Development. Harvard University Press; 2005. Available from: https://www.jstor.org/stable/j.ctvjf9z1f [accessed Nov 9, 2026]ISBN:978-0-674-01686-6

36. Oberski DL, Van Kollenburg GH, Vermunt JK. A Monte Carlo evaluation of three methods to detect local dependence in binary data latent class models. Adv Data Anal Classif 2013 Sept;7(3):267–279. doi: 10.1007/s11634-013-0146-2

37. Vermunt JK. Latent Class Modeling with Covariates: Two Improved Three-Step Approaches. Polit anal 2010;18(4):450–469. doi: 10.1093/pan/mpq025

38. Bakk Z, Tekle FB, Vermunt JK. Estimating the Association between Latent Class Membership and External Variables Using Bias-adjusted Three-step Approaches. Sociological Methodology 2013 Aug;43(1):272–311. doi: 10.1177/0081175012470644

39. Muller CJ, MacLehose RF. Estimating predicted probabilities from logistic regression: different methods correspond to different target populations. International Journal of Epidemiology 2014 June;43(3):962–970. doi: 10.1093/ije/dyu029

40. Holm S. A Simple Sequentially Rejective Multiple Test Procedure. Scandinavian Journal of Statistics [Board of the Foundation of the Scandinavian Journal of Statistics, Wiley]; 1979;6(2):65–70.

41. Benjamini Y, Hochberg Y. Controlling the False Discovery Rate: A Practical and Powerful Approach to Multiple Testing. Journal of the Royal Statistical Society Series B: Statistical Methodology 1995 Jan 1;57(1):289–300. doi: 10.1111/j.2517-6161.1995.tb02031.x

42. Bolck A, Croon M, Hagenaars J. Estimating Latent Structure Models with Categorical Variables: One-Step Versus Three-Step Estimators. Polit anal 2004;12(1):3–27. doi: 10.1093/pan/mph001

43. R Core Team. R: The R Project for Statistical Computing. Available from: https://www.r-project.org/ [accessed Apr 15, 2025]

44. Ueda M, Birnbaum ML, Liu Y, Yu Q, Tian X, Mirer A, Ramanathan S, Sinyor M. Help-Seeking in the Age of AI: Cross-Sectional Survey of the Use and Perceptions of AI-Based Mental Health Support Among US Adults. JMIR Ment Health JMIR; 2026 Mar 30; doi: 10.2196/88196

45. Koda M, Harada N, Matsui K, Stickley A, Fujii K, Hozawa A, Tabuchi T. Mental Health Needs and Emotional-Support Artificial Intelligence Use. JAMA Netw Open 2026 Nov 17;9(11):e2644315. PMID:43043643

46. Rickwood D, Deane FP, Wilson CJ, Ciarrochi J. Young people’s help-seeking for mental health problems. Australian e-Journal for the Advancement of Mental Health 2005 Jan;4(3):218–251. doi: 10.5172/jamh.4.3.218

47. Rogler LH, Cortes DE. Help-seeking pathways: a unifying concept in mental health care. Am J Psychiatry 1993 Apr;150(4):554–561. PMID:8465869

48. Cauce AM, Domenech-Rodríguez M, Paradise M, Cochran BN, Shea JM, Srebnik D, Baydar N. Cultural and contextual influences in mental health help seeking: a focus on ethnic minority youth. J Consult Clin Psychol 2002 Feb;70(1):44–55. PMID:11860055

49. Pretorius C, Chambers D, Coyle D. Young People’s Online Help-Seeking and Mental Health Difficulties: Systematic Narrative Review. J Med Internet Res 2019 Nov 19;21(11):e13873. PMID:31742562

50. Gulliver A, Griffiths KM, Christensen H. Perceived barriers and facilitators to mental health help-seeking in young people: a systematic review. BMC Psychiatry 2010 Dec 30;10:113. PMID:21192795

51. Morrin H, Nicholls L, Levin M, Yiend J, Iyengar U, DelGuidice F, Bhattacharyya S, MacCabe J, Tognin S, Twumasi R, Alderson-Day B, Pollak T. Delusions by design? How everyday AIs might be fuelling psychosis (and what can be done about it). PsyArXiv; 2025. doi: 10.31234/osf.io/cmy7n_v5

52. Olisaeloka L, Richardson CG, Wang AY, Munthali RJ, Vigo DV. Safety Mechanisms and Risk Mitigation in Generative AI Mental Health Chatbots: A Systematic Scoping Review. Healthcare Multidisciplinary Digital Publishing Institute; 2026 May 20;14(10):1395. doi: 10.3390/healthcare14101395

53. Fang CM, Liu AR, Danry V, Lee E, Chan SWT, Pataranutaporn P, Maes P, Phang J, Lampe M, Ahmad L, Agarwal S. How AI and Human Behaviors Shape Psychosocial Effects of Chatbot Use: A Longitudinal Randomized Controlled Study. arXiv; 2025. doi: 10.48550/arXiv.2503.17473

54. Shoshani A, Gurfinkel B, Kor A, Ben-Haim Y, Kanarek O, Segev R, Shafir O, Arbel R. Efficacy of a Conversational AI Agent for Psychiatric Symptoms and Digital Therapeutic Alliance: A Randomized Clinical Trial. JAMA Netw Open 2026 Apr 14;9(4):e266713. doi: 10.1001/jamanetworkopen.2026.6713

55. McBain RK, Cantor JH, Zhang LA, Baker O, Zhang F, Burnett A, Kofner A, Breslau J, Stein BD, Mehrotra A, Yu H. Evaluation of Alignment Between Large Language Models and Expert Clinicians in Suicide Risk Assessment. Psychiatric Services American Psychiatric Publishing; 2025 Nov;76:944–950. doi: 10.1176/appi.ps.20250086

56. Moore J, Grabb D, Agnew W, Klyman K, Chancellor S, Ong DC, Haber N. Expressing stigma and inappropriate responses prevents LLMs from safely replacing mental health providers. Proceedings of the 2025 ACM Conference on Fairness, Accountability, and Transparency 2025. p. 599–627. doi: 10.1145/3715275.3732039

57. American Psychological Association. Health advisory: Use of generative AI chatbots and wellness applications for mental health. https://www.apa.org. 2026. Available from: https://www.apa.org/topics/artificial-intelligence-machine-learning/health-advisory-chatbots-wellness-apps [accessed Dec 9, 2026]

58. Pei J, Puyat J, Krausz RM, Richardson C, Munthali R, Hudec K, Wang A, Munro L, Amanvermez Y, Cuijpers P, Bruffaerts R, Vigo D. Understanding the Treatment Disparities in Canadian College Students Experiencing Mental Health Problems: A Regression Analysis. Journal of Adolescent Health 2026 Mar 1;78(3):410–418. doi: 10.1016/j.jadohealth.2025.11.001

59. Lipson SK, Zhou S, Abelson S, Heinze J, Jirsa M, Morigney J, Patterson A, Singh M, Eisenberg D. Trends in college student mental health and help-seeking by race/ethnicity: Findings from the national healthy minds study, 2013–2021. Journal of Affective Disorders 2022 June 1;306:138–147. doi: 10.1016/j.jad.2022.03.038

60. Dunbar MS, Sontag-Padilla L, Ramchand R, Seelam R, Stein BD. Mental Health Service Utilization Among Lesbian, Gay, Bisexual, and Questioning or Queer College Students. Journal of Adolescent Health Elsevier; 2017 Sept 1;61(3):294–301. PMID:28549595

