## Supplementary material for "Generative AI Use Across Profiles of Mental Disorders, Help-seeking and Treatment: Latent Class Analysis": STROBE Checklist

### STROBE Statement—Checklist of items that should be included in reports of *cross-sectional studies*

| Item | Item No | Recommendation | Page No | Relevant text |
| --- | --- | --- | --- | --- |
| Title and abstract | 1a | Indicate the study's design with a commonly used term in the title or abstract | 1 | "Repeated cross-sectional data" from the WMH-ICS survey; latent class analysis named in the title |
| | 1b | Provide an informative and balanced summary of what was done and found | 1–2 | Structured abstract: background, objective, methods, results with estimates and 95% CIs, conclusions |
| Background/rationale | 2 | Explain the scientific background and rationale | 2–3 | Treatment gap in students, rising GenAI use, safety concerns, and the gap left by variable-centred studies |
| Objectives | 3 | State specific objectives, including any prespecified hypotheses | 3 | Four numbered aims; no formal hypotheses stated |
| Study design | 4 | Present key elements of study design early in the paper | 3 | Repeated cross-sectional survey, Canadian arm of the WHO WMH-ICS |
| Setting | 5 | Describe the setting, locations and relevant dates, including recruitment, exposure, follow-up and data collection | 3–4 | Canadian university; continuous administration since February 2020; analysis of 25 waves, May 2025–April 2026; GenAI items added April 2025 |
| Participants | 6a | Give the eligibility criteria and the sources and methods of selection of participants | 3–4 | Biweekly stratified random samples of 350 enrolled students (by sex, age group, year of study, international status); multi-contact recruitment per protocol [22]; analytic sample = valid response to the GenAI item |
| Variables | 7 | Clearly define all outcomes, exposures, predictors, potential confounders and effect modifiers | 4–5 | Nine indicators, primary and secondary outcomes, and covariates defined with categories |
| Data sources/measurement | 8 | For each variable, give sources of data and details of assessment | 4–5; Multimedia Appendix 1 | WHO CIDI DSM-5 screening scales; GenAI questionnaire items in Multimedia Appendix 1 |
| Bias | 9 | Describe any efforts to address potential sources of bias | 6–8, 19 | Bias-adjusted ML three-step correction for classification error; class enumeration without covariates; survey weights for nonresponse; BCH and weighted sensitivity analyses; nonresponse bias acknowledged |
| Study size | 10 | Explain how the study size was arrived at | 4 | Sample size fixed by all available survey waves over 12 months (25 waves; 1,883 responses; 1,067 analytic); no formal sample size calculation |

| | | | | |
|---|---|---|---|---|
| Quantitative variables | 11 | Explain how quantitative variables were handled, including groupings and why | 4–5 | CMD count grouped 0/1/≥2; age in 4 bands; race/ethnicity collapsed for regression because of sparse cells; frequency dichotomized |
| Statistical methods | 12a | Describe all statistical methods, including those used to control for confounding | 6–8 | LCA (poLCA), enumeration criteria, ML three-step covariate and distal outcome models, marginal standardization, bootstrap CIs, Wald tests with Holm and Benjamini–Hochberg adjustment |
| | 12b | Describe any methods used to examine subgroups and interactions | 7 | Common-slopes adjustment model; no interaction analyses (not applicable) |
| | 12c | Explain how missing data were addressed | 8 | Full-information ML for indicators (all 1,067 retained); complete-case covariate models with counts given |
| | 12d | If applicable, describe analytical methods taking account of the sampling strategy | 8 | Survey-weighted pseudo-likelihood models with post-stratification weights (n = 1,050) |
| | 12e | Describe any sensitivity analyses | 8, 17; Multimedia Appendices 4, 6 and 7 | BCH method, survey weights, sex assigned at birth instead of gender, exclusion of gender-diverse students, exploratory five-class model |
| Participants | 13a | Report numbers of individuals at each stage of the study | 4, 8 | 8,750 invited (25 waves × 350) → 1,883 responses → 1,067 analytic; 1,044 adjusted outcome model; 998 covariate model; 1,050 weighted. |
| | 13b | Give reasons for non-participation at each stage | 8 | Exclusions explained (no valid GenAI response, missing covariates) |
| Descriptive data | 14a | Give characteristics of study participants and information on exposures and potential confounders | 9–10, 14–15 | Sociodemographic and clinical characteristics overall, by GenAI use and by class (Tables 1 and 3) |
| | 14b | Indicate number of participants with missing data for each variable of interest | 8, 10 | Missingness by indicator and covariate reported; Table 1 note explains non-summing counts |
| Outcome data | 15 | Report numbers of outcome events or summary measures | 9, 15–16 | 25.2% past-year use (n = 269) overall; class-specific prevalence |
| Main results | 16a | Give unadjusted and confounder-adjusted estimates and their precision, and which confounders were adjusted for | 15–16; Multimedia Appendix 4 | Unadjusted and adjusted prevalence with 95% CIs (Figure 3); adjustment set named (age, gender, race/ethnicity, sexual orientation, immigrant status) |
| | 16b | Report category boundaries when | 5 | Age bands 16–20, 21–24, 25–29, ≥30 years |

| | | | | |
|---|---|---|---|---|
| | | continuous variables were categorized | | |
| | 16c | If relevant, translate relative risk into absolute risk | 15 | Prevalence differences in percentage points reported alongside RRRs |
| Other analyses | 17 | Report other analyses done, such as subgroups, interactions and sensitivity analyses | 16–17; Multimedia Appendices 3–7 | Exploratory outcomes, five-class solution and sensitivity results |
| Key results | 18 | Summarize key results with reference to study objectives | 17 | Four profiles and the gradient in GenAI use across them |
| Limitations | 19 | Discuss limitations, including sources of potential bias or imprecision, with direction and magnitude | 19–20 | Cross-sectional design, 21.5% response rate and nonresponse bias, collapsed ethnic groups, imprecision of the Moderate burden class |
| Interpretation | 20 | Give a cautious overall interpretation considering objectives, limitations, multiplicity and other evidence | 18–20 | Results interpreted against the help-seeking pathway and prior studies; multiplicity handled with Holm and Benjamini–Hochberg |
| Generalizability | 21 | Discuss the generalizability (external validity) of the study results | 19 | Probability-based sample and weighted analyses; nonresponse limits generalizability |
| Funding | 22 | Give the source of funding and the role of funders | 20 | No specific funding; training support for LO named, with no role for funders |

*Note:* An Explanation and Elaboration article discusses each checklist item and gives methodological background and published examples of transparent reporting. The STROBE checklist is best used in conjunction with this article. Reference: von Elm E, Altman DG, Egger M, Pocock SJ, Gøtzsche PC, Vandenbroucke JP. The Strengthening the Reporting of Observational Studies in Epidemiology (STROBE) statement: guidelines for reporting observational studies. BMJ 2007;335(7624):806–808. Information on the STROBE Initiative is available at www.strobe-statement.org.
