## Supplementary material for "Generative AI Use Across Profiles of Mental Disorders, Help-seeking and Treatment: Latent Class Analysis": CHERRIES Checklist

| Item | Checklist item | How addressed |
| --- | --- | --- |
| Design | Describe survey design (target population, sample frame, sample type) | Closed, probability-based survey of enrolled students; biweekly stratified random samples of 350 (Methods: Study Design and Data Source) |
| IRB approval | State IRB approval | UBC Behavioural Research Ethics Board (H19-02538); amendment for the GenAI items in April 2025 (Methods: Ethics) |
| Informed consent | Describe the consent process | Voluntary participation with informed consent before the survey (Methods: Ethics); the consent form, including study purpose, investigators and data handling, is in the protocol [22] |
| Data protection | Describe mechanisms to protect unauthorized access | Administered in UBC Qualtrics under Canadian licenses, with data stored on servers in Canada in line with data-residency requirements; responses anonymous, with IP addresses and location not recorded; data on secure institutional storage, accessible only to designated team members [22] |
| Development and pretesting | State how the questionnaire was developed and tested | WMH-ICS instrument adapted to the Canadian context by the UBC team, with ongoing input from a student advisory board [22]; GenAI items in Multimedia Appendix 1 |
| Open vs closed survey | Open (anyone) or closed (invited only) survey | Closed: invitation-only access |
| Contact mode | Initial contact online or offline | Email invitations with reminders |
| Advertising the survey | How and where the survey was announced | Not advertised; invitation only |
| Web/email | Survey administered on a website or by email | Web survey in Qualtrics, opened through individual email links |

| Item | Checklist item | How addressed |
| --- | --- | --- |
| Context | Description of the website and audience | WHO WMH-ICS Canada student survey; tailored list of support services shown on completion (Methods: Ethics) |
| Mandatory/voluntary | Whether participation was mandatory or voluntary | Voluntary |
| Incentives | Incentives offered | Participants entered into an annual prize draw for gift cards (CAD $100 and $500) |
| Time/date | Timeframe of data collection | May 2025 to April 2026, 25 biweekly waves |
| Randomization of items | Whether item order was randomized | Not randomized; fixed item order |
| Adaptive questioning | Use of conditional display (skip logic) | Yes: perceived need asked only of students without care; GenAI follow-up items skipped by never-users (Methods: Latent Class Indicators; Multimedia Appendix 1) |
| Number of items | Number of items per page and in total | Full questionnaire in the protocol [22]; takes about 20 to 30 minutes to complete; GenAI module of 5 items (Multimedia Appendix 1) |
| Number of screens | Number of pages | Page layout as in the full questionnaire in the protocol [22] |
| Completeness check | Whether checks for completeness were done | Responses not forced; item missingness reported per variable (Methods: Missing Data) |
| Review step | Whether respondents could review and change answers | Yes: respondents could go back and change answers before submitting |
| Unique site visitor | How unique visitors were determined | Not applicable: closed survey with individual invitation links |
| View rate | Ratio of unique visitors to survey page views | Not applicable: closed survey |
| Participation rate | Ratio of those who agreed to participate to visitors | Adjusted response rate 21.5% (AAPOR weighted Response Rate 1 for two-phase designs) |

| Item | Checklist item | How addressed |
| --- | --- | --- |
| Completion rate | Ratio of completers to those who agreed | 1,883 responses; 1,067 answered the GenAI item; 1,050 completers with valid weights (Methods: Missing Data) |
| Cookies used | Whether cookies were used to prevent multiple entries | Qualtrics "prevent multiple submissions" setting enabled [22] |
| IP check | Whether IP addresses were checked | Not used; IP addresses are not recorded, to keep responses anonymous [22] |
| Log file analysis | Whether log files were analyzed for duplicates | Responses screened for duplicates, and duplicates removed |
| Registration | Whether registration or unique links limited entries | Individual invitation links; previously sampled students excluded from new samples [22] |
| Handling of incomplete questionnaires | Whether incomplete questionnaires were analyzed | Included if the GenAI item was answered; partial indicator data handled by maximum likelihood (Methods: Missing Data and Software) |
| Atypical timestamps | Whether questionnaires submitted too fast were excluded | No timestamp-based exclusions |
| Statistical correction | Whether weighting or propensity scores were used | Post-stratification weights by gender, age, year of study and international status, used in sensitivity analyses (Methods: Sensitivity Analyses) |

All CHERRIES items are addressed, from the manuscript or the published WMH-ICS Canada protocol [22].


*Reference:* Eysenbach G. Improving the quality of web surveys: the Checklist for Reporting Results of Internet E-Surveys (CHERRIES). J Med Internet Res 2004;6(3):e34. doi:10.2196/jmir.6.3.e34
