## Supplementary material for "Generative AI Use Across Profiles of Mental Disorders, Help-seeking and Treatment: Latent Class Analysis": Multimedia Appendix 1-7: Multimedia_Appendix_1.docx

**Appendix 1: GenAI use questions added to the WMH-ICS Survey**

1. Have you ever used Artificial Intelligence (AI) chatbots or apps (e.g., ChatGPT, Claude, Gemini, DeepSeek, Replika etc.) for mental health support or emotional wellbeing in the past 12 months?

☐ Never used (**skip to Q 4 & 5**)

☐ Used, but not in the past 12 months

☐ Occasionally (a few times in the past 12 months)

☐ Monthly (at least once a month)

☐ Weekly (at least once a week)

☐ Daily or almost daily

2. For what purpose(s) have you used AI chatbots/apps for mental health support or emotional wellbeing? (Select all that apply)

☐ To seek information or advice about mental health issues

☐ To seek information or advice regarding substance use (e.g alcohol, opioid, cannabis use, vaping etc.)

☐ To manage stress related to academic workload, finances, relationships etc.

☐ For emotional support, companionship or reducing loneliness

☐ For general well-being (e.g., relaxation, mindfulness, motivation)

☐ As an alternative or supplement to therapy/counselling

☐ Other (please specify) ________

3. Overall, how would you rate the impact of the AI chatbots/apps you have used on your emotional wellbeing or mental health needs?

☐ Very negative impact

☐ Somewhat negative impact	☐ No impact

☐ Somewhat positive impact

☐ Very positive impact

4. What are your reasons for not using AI chatbots/apps for mental health support?

(Select all that apply)

☐ Privacy/security concerns about sharing personal information

☐ Don't trust AI to handle mental health concerns

☐ Prefer human interaction for mental health and emotional support

☐ Already have sufficient support from other sources (e.g., counsellor, friends, family)

☐ Unsure about how to use these tools effectively

☐ Concerned about becoming too dependent on AI support

☐ Don't have mental health or emotional support needs

☐ Other (please specify) ________

5. **I**f you needed mental health or emotional well-being support in the future, how likely would you be to use an AI chatbot or app?"

☐ Very unlikely	☐ Unlikely	☐ Neutral	☐ Likely	☐ Very likely
