## Supplementary material for "Generative AI Use Across Profiles of Mental Disorders, Help-seeking and Treatment: Latent Class Analysis": Multimedia Appendix 1-7: Multimedia_Appendix_2.docx

**Appendix 2: Class sizes and class-conditional probabilities in the primary (four-class) model.**

|  | Low burden, no care | Mild burden, received care | Moderate burden, no care | High burden, received care |
| --- | --- | --- | --- | --- |
| Class size | 0.32 | 0.25 | 0.16 | 0.27 |
| CMD count: 0 | 0.81 | 0.54 | 0.35 | 0.06 |
| CMD count: 1 | 0.16 | 0.35 | 0.35 | 0.26 |
| CMD count: 2+ | 0.03 | 0.11 | 0.30 | 0.68 |
| Severe mental illness | 0.02 | 0.09 | 0.07 | 0.28 |
| Alcohol or substance use disorder | 0.08 | 0.13 | 0.09 | 0.24 |
| Suicidal ideation or attempt | 0.03 | 0.28 | 0.24 | 0.64 |
| Functional impairment | 0.01 | 0.11 | 0.33 | 0.74 |
| Care status: no need, no care | 0.94 | 0.06 | 0.73 | 0.03 |
| Care status: needed, not received | 0.03 | 0.39 | 0.27 | 0.29 |
| Care status: received care | 0.03 | 0.55 | 0.00 | 0.68 |
| Digital help-seeking | 0.13 | 0.73 | 0.15 | 0.84 |
| Social support: low | 0.14 | 0.12 | 0.34 | 0.34 |
| Social support: moderate | 0.30 | 0.30 | 0.37 | 0.29 |
| Social support: high | 0.56 | 0.58 | 0.29 | 0.36 |
| Psychosocial stress | 0.16 | 0.33 | 0.88 | 0.92 |

*Note:* *Each column sums to 1 within each three-level indicator.*
