## Supplementary material for "Generative AI Use Across Profiles of Mental Disorders, Help-seeking and Treatment: Latent Class Analysis": Multimedia Appendix 1-7: Multimedia_Appendix_3.docx

**A: Five**-**class solution**

In the five-class model, four classes closely resemble those of the primary four-class analysis but distinguished an additional class (7.7% of the sample; 91 students by modal assignment) (**Figure 2)**. Most of its members had been assigned to the mild burden (44), high burden (24) and moderate burden (23) classes of the four-class model. It was labelled Moderate burden/unmet need. This class was characterized by high probabilities of perceived unmet need for mental healthcare (79%), prior digital help-seeking (77%), severe psychosocial stress (77%), and suicidal ideation or attempt (42%). Its average posterior classification probability was 0.65, indicating greater classification uncertainty than in the four-class solution. The additional class was distinguished from the other moderate burden class (labelled Moderate burden/low need in the five-class solution) primarily by perceived need for care and prior digital help-seeking. The probability of reporting unmet need was 79% versus 19%, while the probability of prior digital help-seeking was 77% versus 2%, respectively.

Adjusted past-year GenAI use in the Moderate burden/unmet-need class was 43.9% (95% CI 28.9–60.4), comparable to the High burden/received care class (39.1%, 95% CI 32.3–46.1) (**part D**). Following Holm correction, use in the unmet-need class was significantly higher than in the Low-burden class (difference, 32.9 percentage points; 95% CI 17.3–49.4; P<.001), but not significantly different from the other classes. The overall association between class membership and GenAI use remained significant (χ²₄ = 62.6, P<.001), and adjusted prevalence estimates for the four corresponding classes differed by no more than 2.5 percentage points from the primary analysis. These findings supported the overall robustness of the four-class results while identifying a potentially distinct subgroup characterized by unmet care needs and substantial GenAI use.

**B: Latent class profiles in the five-class solution.**

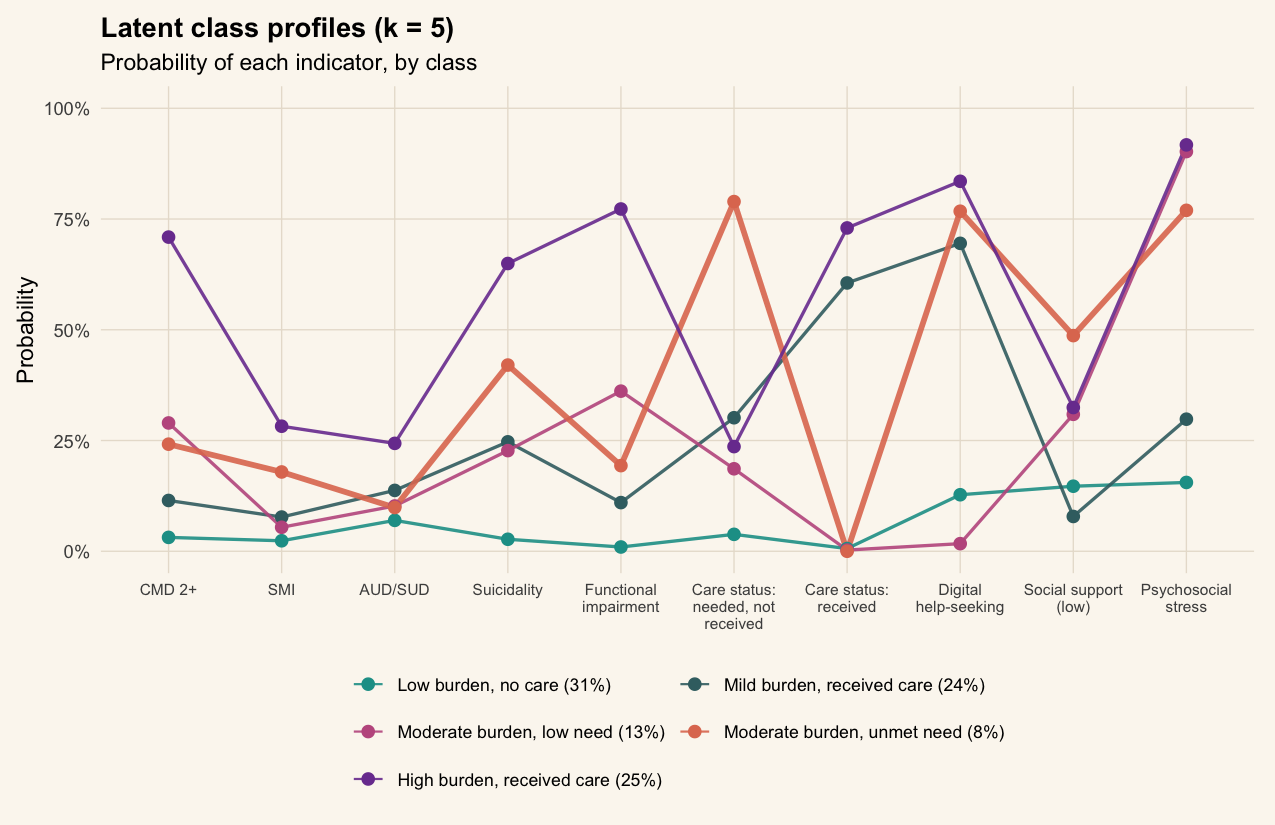

Latent class profiles in the five-class solution. *Points show the probability of each indicator in each class.*

**C: Class sizes and class-conditional probabilities, five-class model**. Each column sums to 1 within each three-level indicator.

|  | **Low burden,**  **no care** | | **Mild burden, received care** | **Moderate burden,**  **low need** | **Moderate burden,**  **unmet need** | **High burden, received care** |
| --- | --- | --- | --- | --- | --- | --- |
| Class size | | 0.31 | 0.24 | 0.13 | 0.08 | 0.25 |
| Average posterior probability | | 0.87 | 0.86 | 0.75 | 0.65 | 0.90 |
| CMD count: 0 | | 0.82 | 0.56 | 0.38 | 0.24 | 0.06 |
| CMD count: 1 | | 0.15 | 0.32 | 0.33 | 0.52 | 0.23 |
| CMD count: 2+ | | 0.03 | 0.11 | 0.29 | 0.24 | 0.71 |
| Severe mental illness | | 0.02 | 0.08 | 0.05 | 0.18 | 0.28 |
| Alcohol or substance use disorder | | 0.07 | 0.14 | 0.10 | 0.10 | 0.24 |
| Suicidal ideation or attempt | | 0.03 | 0.25 | 0.23 | 0.42 | 0.65 |
| Functional impairment | | 0.01 | 0.11 | 0.36 | 0.19 | 0.77 |
| Care status: no need, no care | | 0.96 | 0.09 | 0.81 | 0.21 | 0.03 |
| Care status: needed, not received | | 0.04 | 0.30 | 0.19 | 0.79 | 0.24 |
| Care status: received care | | 0.01 | 0.61 | 0.00 | 0.00 | 0.73 |
| Digital help-seeking | | 0.13 | 0.70 | 0.02 | 0.77 | 0.84 |
| Social support: low | | 0.15 | 0.08 | 0.31 | 0.49 | 0.32 |
| Social support: moderate | | 0.31 | 0.26 | 0.34 | 0.51 | 0.29 |
| Social support: high | | 0.54 | 0.67 | 0.35 | 0.00 | 0.39 |
| Psychosocial stress | | 0.16 | 0.30 | 0.90 | 0.77 | 0.92 |

**D**. **GenAI use for mental health or emotional support in the past year, five-class model** (n = 1044)

| Class | Assigned class,  n/N (%) | Unadjusted | Adjusted | Adjusted,  four-class model |
| --- | --- | --- | --- | --- |
| Low burden, no care | 49/346 (14.2%) | 12.3% (8.1–16.9) | 11.0% (6.9–15.3) | 11.5% (7.5–15.7) |
| Mild burden, received care | 58/237 (24.5%) | 23.5% (17.3–30.4) | 26.6% (19.1–34.0) | 28.8% (21.5–36.2) |
| Moderate burden, low need | 35/138 (25.4%) | 25.0% (14.9–34.7) | 19.4% (10.1–29.5) | 20.8% (12.7–30.0) |
| Moderate burden, unmet need | 39/91 (42.9%) | 51.3% (35.9–66.9) | 43.9% (28.9–60.4) |  |
| High burden, received care | 88/255 (34.5%) | 34.8% (28.2–41.6) | 39.1% (32.3–46.1) | 41.6% (35.1–48.3) |

*Note: ML three-step; 95% CI from 1,000 fixed-measurement bootstraps). Adjusted for age, gender, race/ethnicity, sexual orientation and immigrant status, n = 1044. The last column repeats the primary four-class estimates (Multimedia Appendix 4) for comparison.*
