## Supplementary material for "Generative AI Use Across Profiles of Mental Disorders, Help-seeking and Treatment: Latent Class Analysis": Multimedia Appendix 1-7: Multimedia_Appendix_4.docx

**Appendix 4**: **Unadjusted and adjusted prevalence of past-year GenAI use across latent classes, by analytical sample**. Unadjusted full sample (n = 1067), unadjusted complete case sample (n = 1044) and adjusted (n = 1044).

| **Class** | **Unadjusted,**  **full (n = 1,067)** | **Unadjusted,**  **complete case**  **(n = 1,044)** | **Adjusted (Primary)**  **(n = 1,044)** |
| --- | --- | --- | --- |
| Low burden, no care | 12.7% (8.3–17.3) | 12.6% (8.5–17.3) | 11.5% (7.5–15.7) |
| Mild burden, received care | 26.5% (20.2–32.7) | 25.5% (18.9–32.5) | 28.8% (21.5–36.2) |
| Moderate burden, no care | 27.1% (19.0–35.9) | 25.4% (16.7–34.7) | 20.8% (12.7–30.0) |
| High burden, received care | 37.8% (31.5–44.2) | 38.1% (31.9–45.0) | 41.6% (35.1–48.3) |

**Note**: *Values are percentages (95% confidence intervals). Prevalence estimates were obtained using the maximum-likelihood three-step approach, accounting for latent class classification error. Adjusted estimates controlled for age, gender, race/ethnicity, sexual orientation, and immigrant status. Confidence intervals were estimated using 1,000 bootstrap resamples with the latent class measurement model held fixed. Complete cases were respondents with nonmissing adjustment covariates.*
