## Supplementary material for "Generative AI Use Across Profiles of Mental Disorders, Help-seeking and Treatment: Latent Class Analysis": Multimedia Appendix 1-7: Multimedia_Appendix_5.docx

**A**: **Purposes, frequency, and perceived impact of generative AI use across latent classes**

| **Outcome** | **Low burden/**  **no care** | **Mild burden/**  **received care** | **Moderate burden/ no care** | **High burden/**  **received care** | **P** |
| --- | --- | --- | --- | --- | --- |
| **Purposes of use**  (n = 268) |  |  |  |  |  |
| Informational use | 49.2 (32.9–64.3) | 52.1 (38.0–67.4) | 60.3 (42.2–80.9) | 71.3 (61.5–80.7) | .107 |
| Emotional support | 35.0 (20.0–50.8) | 48.3 (34.8–63.2) | 57.8 (39.9–78.9) | 58.6 (47.7–69.0) | .126 |
| Coping | 66.4 (49.9–81.8) | 76.1 (64.7–89.1) | 76.6 (58.5–92.8) | 71.1 (61.0–80.5) | .814 |
| Supplement/substitute for therapy | 18.1 (6.0–31.6) | 33.6 (20.4–46.8) | 32.4 (13.8–50.0) | 53.0 (42.6–64.0) | .002 |
| **Frequency**  (n = 269) |  |  |  |  |  |
| Regular use (≥monthly) | 29.6 (14.9–44.0) | 31.5 (18.6–45.5) | 31.0 (12.9–49.6) | 48.8 (37.9–60.3) | .103 |
| **Perceived impact**  (n = 325) |  |  |  |  |  |
| Positive perceived impact | 72.2 (61.0–84.8) | 77.0 (65.1–87.9) | 75.5 (60.2–89.2) | 72.7 (62.9–81.3) | .951 |

Note: Values are estimated percentages (95% confidence intervals) obtained using the bias adjusted maximum-likelihood three-step approach to account for latent class classification uncertainty. Confidence intervals were calculated from 1,000 bootstrap resamples with the latent class measurement model held fixed. Purposes and frequency were assessed among past-year GenAI users; perceived impact was assessed among lifetime users. P values represent omnibus tests of differences across the four classes. P values for the four purposes of use were adjusted using the Benjamini–Hochberg procedure; those for frequency and perceived impact were unadjusted. Regular use was defined as at least monthly use, and positive perceived impact as somewhat or very positive impact on mental health or emotional needs.

**B**: Students using GenAI as a therapy supplement or substitute (n = 101), by treatment/care status in the past year:

| Class | Users | Received care | Needed, not received | No need, no care |
| --- | --- | --- | --- | --- |
| Low burden | 9 | 0 | 0 | 9 |
| Mild burden | 26 | 15 | 10 | 1 |
| Moderate burden | 14 | 0 | 4 | 10 |
| High burden | 52 | 37 | 14 | 1 |
| All | 101 | 52 (51%) | 28 (28%) | 21 (21%) |
