## Supplementary material for "Generative AI Use Across Profiles of Mental Disorders, Help-seeking and Treatment: Latent Class Analysis": Multimedia Appendix 1-7: Multimedia_Appendix_6.docx

**Appendix 6**: **GenAI use across latent classes, ML three-step vs BCH three-step.**

| **Class** | **ML three-step (unadjusted)** | | **BCH (unadjusted)** | **ML three-step (adjusted)** | **BCH (adjusted)** |
| --- | --- | --- | --- | --- | --- |
| Low burden, no care | | 12.7% | 12.7% (8.2–17.3) | 11.5% | 11.4% |
| Mild burden, received care | | 26.5% | 26.5% (20.1–32.8) | 28.8% | 29.3% |
| Moderate burden, no care | | 27.1% | 27.1% (18.9–36.0) | 20.8% | 20.7% |
| High burden, received care | | 37.8% | 37.8% (31.5–44.2) | 41.6% | 42.2% |
