## Supplementary material for "Generative AI Use Across Profiles of Mental Disorders, Help-seeking and Treatment: Latent Class Analysis": Multimedia Appendix 1-7: Multimedia_Appendix_7.docx

**A**: **Past-year GenAI use by class, unweighted vs weighted (ML three-step).** Weighted unadjusted n = 1050; weighted adjusted n = 1040.

| **Class** | **Unweighted, adjusted** | **Weighted, unadjusted** | **Weighted, adjusted** |
| --- | --- | --- | --- |
| Low burden, no care | 11.5% (7.5–15.7) | 11.9% (7.6–16.5) | 11.1% (6.8–15.6) |
| Mild burden, received care | 28.8% (21.5–36.2) | 27.9% (20.7–35.9) | 29.6% (21.6–37.2) |
| Moderate burden, no care | 20.8% (12.7–30.0) | 28.7% (19.7–37.1) | 23.1% (14.7–32.0) |
| High burden, received care | 41.6% (35.1–48.3) | 38.2% (31.3–45.2) | 42.1% (34.6–49.8) |

**B: Covariates of latent class membership, survey-weighted (ML three-step; n=994).** Relative risk ratios (95% CI) vs the Low burden/no care class.

| Covariate | Mild burden/received care | Moderate burden/no care | High burden/received care |
| --- | --- | --- | --- |
| Age 21–24 | 1.72 (0.87–3.55) | 0.50 (0.24–1.00) | 1.34 (0.80–2.28) |
| Age 25–29 | 3.26 (1.67–7.42)* | 0.32 (0.06–0.83)* | 1.09 (0.48–2.31) |
| Age ≥30 | 1.82 (0.84–4.16) | 0.64 (0.23–1.40) | 1.62 (0.85–3.00) |
| Man (vs woman) | 0.40 (0.20–0.67)* | 1.04 (0.57–1.86) | 0.52 (0.31–0.84)* |
| Asian (vs White) | 0.39 (0.20–0.72)* | 2.36 (1.07–6.93)* | 0.98 (0.55–1.71) |
| Other race (vs White) | 0.66 (0.33–1.21) | 1.75 (0.66–5.62) | 1.48 (0.76–2.76) |
| Sexual minority (vs heterosexual) | 3.71 (2.07–7.38)* | 1.68 (0.66–3.97) | 6.97 (4.33–13.11)* |
| Immigrant (vs Canadian-born) | 1.88 (1.14–3.25)* | 1.37 (0.79–2.45) | 1.53 (0.99–2.55) |

*Note: Reference age 16–20. The latent class measurement model and classification-error matrix were held fixed; estimates used weighted pseudo-likelihood with 1,000 bootstrap resamples. Unweighted estimates are in Table 4. * 95% CI excludes 1.*
